# Integrating Large Language Models and Machine Learning for Venous Thromboembolism Phenotyping Using Notes and Claims

**DOI:** 10.64898/2026.12.15.26370566

**Authors:** Bowen Gu, Richeek Pradhan, Arielle Langer, Haritha Pillai, Joyce Lii, Mufaddal Mahesri, Daniel Scarnecchia, Joshua C. Smith, Terrence Lee, Jamal T. Jones, Richard Forshee, Fatma M. Shebl, José J. Hernández-Muñoz, Mengshi Zhou, Sascha Dublin, David J. Cronkite, Nicole M. Gatto, Jie Yang, Rishi J. Desai

## Abstract

Medical product safety surveillance relies on computable phenotypes; however, the most efficient approach to integrate large language models (LLMs) in phenotyping remains uncertain. We evaluated LLMs for generating training labels and directly classifying venous thromboembolism using linked claims and electronic health records. Three supervised models were trained on composite silver labels derived from claims and clinical criteria or LLM-generated silver labels from imaging reports, using claims features alone or augmented with clinical concepts. Internal testing included 150 manually adjudicated candidate events and 344 matched non-cases. LLM-generated labels improved positive predictive value (PPV), with logistic regression achieving 78.38% PPV (95% CI, 65.71-90.70%) at an 80% probability threshold. Model recall was generally compromised when selecting a threshold for higher PPV. Direct LLM classification achieved PPVs below 45% and required substantially greater computational resources. Using LLMs for training-label generation therefore offers a more computationally efficient approach than direct LLM classification.

## Introduction

Large-scale active medical product safety surveillance networks, including the US Food and Drug Administration (FDA) Sentinel Initiative, rely on insurance claims and electronic health records (EHRs) to identify clinical outcomes.^1,2^ For outcomes that are not reliably captured by diagnosis codes alone, probabilistic computable phenotyping algorithms can combine information from diagnoses, medication dispensing, procedures, and other clinical data.^3^ However, developing these algorithms requires labeled training data, and generating labels through manual chart review can demand substantial time and clinical expertise. Reducing this annotation burden while maintaining accurate outcome ascertainment is therefore an important priority for scalable phenotype development.

Large language models (LLMs) offer a potential way to reduce this burden. Their zero-shot capabilities allow them to extract and classify information from clinical notes without task-specific model training or labeled examples in the prompt, as demonstrated for medication extraction and discontinuation identification.^4^ This capability could be used to generate training labels from clinical text. These automatically generated labels would constitute silver labels, distinct from gold labels established through manual adjudication, and could support training of computationally efficient non-LLM phenotyping models. Alternatively, LLMs can review patient profiles constructed from structured data to assess case status directly.^5^ The relative accuracy and computational requirements of these approaches need to be evaluated to determine how LLMs can best support large-scale safety surveillance.

Venous thromboembolism (VTE), including deep vein thrombosis (DVT) and pulmonary embolism (PE), provides a clinically important example for evaluating these approaches in postmarketing safety research. Claims-based ascertainment remains imperfect: validation studies reported a positive predictive value (PPV) of 75.5% among patients with rheumatoid arthritis^6^ and 61% overall among intravenous immune globulin users in Sentinel, with substantial variation by diagnosis-code position.^7^ A Sentinel study suggested that natural language processing (NLP) of imaging reports may help improve VTE ascertainment beyond claims data alone.^8^ Reports from venous duplex ultrasound for DVT and computed tomography pulmonary angiography for PE provide evidence of VTE, but imaging report text may not be available in surveillance data sources. An approach that uses imaging reports to generate training labels where available, then applies trained phenotyping models to claims-based or EHR-derived features, could help address this limitation.

In this study, we evaluated LLM integration into PhenoSCALE, a semi-automated pipeline for phenotype development and validation,^9^ using linked claims and EHR data from the Mass General Brigham site of the FDA Sentinel Real World Evidence Data Enterprise (RWE-DE).^10^ We compared three non-LLM models—logistic regression,^11,12^, XGBoost^13^, and TabPFN^14^ —trained using either silver labels derived from claims and EHR criteria or LLM-generated silver labels from imaging reports (**Figure 1**). We evaluated models using claims-only features and claims augmented with NLP-derived EHR features, and compared them with an LLM that classified the same feature sets, expressed in plain English, with and without fine-tuning. We assessed performance in an internal test set containing manually adjudicated VTE candidates and matched non-cases, compared computational requirements, examined non-LLM feature importance, and assessed the effect of using different LLMs for label generation. The algorithms were designed for retrospective VTE case detection in pharmacoepidemiologic research, using information recorded within 30 days before and after the VTE index date to support ascertainment of an event that may already have occurred.

**Figure 1.**
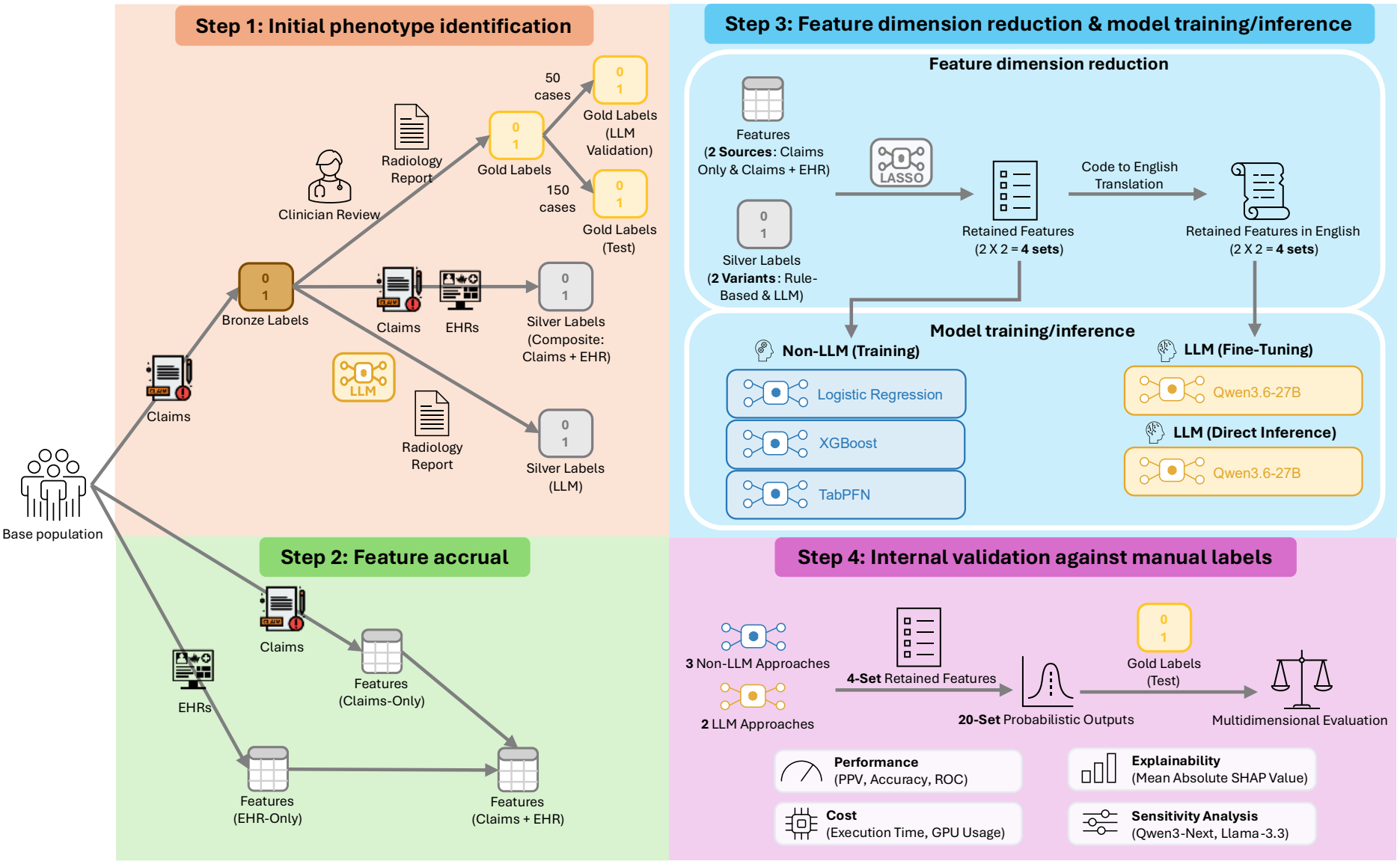
Computable phenotyping development workflow. A more detailed workflow about how the VTE dataset was created (Step 1 & 2) is in **Appendix 4**.

## Methods

### Dataset Construction

#### Data source and study cohort

We used data from the Mass General Brigham (MGB) site of the RWE-DE.^10^ Briefly, MGB is the largest health system in Massachusetts and includes two major teaching hospitals and a network of specialty and community hospitals, as well as specialty practices, urgent care centers, and outpatient clinics. Electronic health records (EHRs) from the MGB system between 2000 and 2020 are linked to claims from fee-for-service Medicare (2007-2020) and Medicaid (2000-2018) and have been routinely used for method development work for the FDA Sentinel Initiative.^9,15^ Insurance claims from Medicaid and Medicare Parts A, B, and D have been converted to the Sentinel Common Data Model and have passed strict quality assurance standards according to our routine process.^16,17^

We identified a base cohort of adults aged ≥18 years with at least one recorded encounter in the MGB EHR on or after October 1, 2015 (**Appendix 4a**). Cohort entry was the date of the first qualifying encounter during this period. Eligible patients were required to have at least 6 months of continuous Medicare or Medicaid enrollment immediately before cohort entry. Patients were eligible to be sampled as cases or non-cases from cohort entry until the earliest occurrence of death, insurance disenrollment, or the end of the study period on December 31, 2020.

#### Initial phenotype identification

For each patient in the base cohort, we identified “bronze label” cases using a high-sensitivity definition requiring at least one ICD-10 code indicating VTE in any diagnosis position in inpatient or outpatient insurance claims (**Figure 1, Appendix 4a**). Patients without a qualifying code were assigned a negative bronze label. Patients were required to have no VTE in the 180-day baseline period, and any VTE code appearing during the follow-up qualified as a positive bronze label, with the date of the VTE code assigned as the bronze index date.

Among patients with positive bronze labels, we assigned silver labels using two separate approaches intended to achieve higher specificity (**Figure 1, Appendix 4b**). For the claims/EHR approach, a positive silver label required either an anticoagulant prescription fill recorded in claims within 30 days after the bronze index date^6^ or mentions of VTE-related terms in at least two EHR clinical notes (note type unrestricted) documented on separate days within ±30 days of the bronze index date.^18^ We named the label derived from the claims/EHR approach the “composite silver label”, as it is an aggregation of labels derived from both the claims and the EHR. Patients who met neither criterion were assigned a negative composite silver label.

For the LLM approach, patients with positive bronze labels were eligible for label assignment if imaging reports from inpatient or outpatient settings were available. We selected widely used open-source models with high capability, including Llama-3.1-70B-Instruct^19,20^, Llama-3.3-70B-Instruct^20,21^, Qwen3-Next-80B-A3B-Instruct^22,23^, Qwen3-Next-80B-A3B-Thinking^22,24^, Qwen3.5-122B-A10B^25^, Qwen3.5-27B^26^, Qwen3.5-27B-Claude-4.6-Opus-Reasoning-Distilled^27^, gemma-4-31B-it^28,29^, and Qwen3.6-27B^30^. We evaluated the performance of Qwen3.5-122B-A10B, Qwen3.5-27B, Qwen3.5-27B-Claude-4.6-Opus-Reasoning-Distilled, gemma-4-31B-it, and Qwen3.6-27B with reasoning capabilities switched on and off. With reasoning enabled, these models generated an intermediate reasoning process before producing their final response; with reasoning disabled, they provided the response directly. Details of the LLMs used in this study can be found in **Appendix 5**. All candidate LLMs were evaluated on a 50-case validation set, described below, and the model with the highest accuracy was selected to generate the LLM silver labels.

Using the selected LLM, we processed each imaging report separately with the same prompt used for model selection (**Appendix 7**). The prompt instructed the model to classify a report as confirming VTE when current imaging findings confirmed DVT or PE and as refuting VTE when findings were negative or mentioned only historical VTE without current imaging evidence. The model considered both the findings and impression/conclusion sections, giving precedence to the impression/conclusion when they conflicted, and returned a binary response (“VTE: Yes/No”). We then aggregated the report-level responses for each patient. A patient received a positive LLM silver label if at least one report confirmed VTE and a negative label if none of the evaluated reports confirmed VTE.

We further created a manually adjudicated “gold label” subset for validation (**Figure 1, Appendix 4b**). Among patients with positive bronze labels and available imaging reports, we sampled 50 potential DVT cases and 50 potential PE cases from each care setting, inpatient and outpatient, yielding 200 candidate cases. Manual reviewers (HP, MM) adjudicated each candidate event as confirmed or not confirmed VTE using an abstraction form developed from the criteria in a prior Sentinel VTE validation study.^7^ Among the 200 cases, 50 formed the validation set used to select the LLM for silver-label generation. The remaining 150 cases, together with 344 matched non-cases, were used for model performance evaluation. Subgroup analyses were performed by inpatient or outpatient care setting.

We used risk-set sampling to select non-cases from the base cohort (**Appendix 4c**). For each bronze event, eligible non-cases had no recorded VTE during follow-up up to the corresponding bronze index date. A patient could serve as a non-case for multiple bronze events and could subsequently become a bronze case. We sampled up to five non-cases for each bronze event, matching on care setting (inpatient or outpatient), exact age, and sex. This matching helped distinguish VTE-specific features from background clinical information recorded among similar patients receiving care for other conditions.

#### Feature Accrual

##### Claims-Based Features

We used a data-driven approach to identify structured codes associated with bronze-label VTE events within a feature assessment window of 30 days before and after the bronze event index date (**Appendix 4d**). Structured codes, including ICD codes, National Drug Codes (NDCs), and Current Procedural Terminology (CPT) codes, were extracted from insurance claims. To identify claims features associated with VTE, we calculated odds ratios and 95% confidence intervals comparing the presence of each candidate code within the feature assessment window between bronze events and their matched non-cases. We retained codes whose lower 95% confidence limit exceeded 1, indicating that they were more likely to be present among bronze events than among matched non-cases.

##### EHR-Based Features

We applied automated feature engineering for phenotyping (AFEP) to construct a dictionary of VTE-related concepts for extracting information from free-text EHR notes (**Appendix 4e**).^31^ Using the publicly available NLP system cTAKES^32^, we extracted Unified Medical Language System (UMLS) concepts, represented by concept unique identifiers (CUIs), from five clinical knowledge articles on VTE: Cleveland Clinic^33^, CDC^34^, Mayo Clinic^35^, Merck Manual^36^, and NHLBI^37^. All CUIs appearing in at least three of the five articles underwent human review. Reviewers removed CUIs considered not specifically relevant to VTE, and the remaining CUIs formed the EHR feature dictionary. For each retained CUI, we defined one feature per patient as the number of mentions of the corresponding concept in that patient’s EHR notes during the study period.

#### Feature dimension reduction & model training/inference

After accruing claims-based and EHR-based features, we performed least absolute shrinkage and selection operator (LASSO) regression with 10-fold cross-validation to select features for VTE prediction (**Figure 1**).^38^ LASSO applied an L1 penalty to the feature coefficients, and only features with nonzero coefficients were retained. Feature selection was performed for four configurations combining two feature sets—claims-only and claims and EHR features—with two label types: composite silver labels and LLM silver labels.

For each configuration, we evaluated three non-LLM approaches: logistic regression,^11,12^ XGBoost,^13^ and TabPFN,^14^ representing regression, boosting, and tabular foundation modeling, respectively (**Figure 1**). Each model used the corresponding LASSO-selected features and silver labels for training and was subsequently evaluated on the test set.

We also evaluated two LLM approaches using the same LLM selected for silver-label generation. In the first approach, we fine-tuned the LLM using low-rank adaptation (LoRA^39^) on the corresponding LASSO-selected features and either composite or LLM silver labels, then performed inference on the test set. In the second approach, we used the LLM for direct inference on the test set without fine-tuning, providing the features selected for each configuration. For both LLM approaches, we converted the tabular feature data into plain-text patient profiles. Each feature code was mapped to its English description. Claims-based feature values were expressed as “Present/Absent in the patient’s claims data,” whereas EHR-based feature values were expressed as “Appeared X time(s) in the patient’s EHR notes.” Parameter settings and software package versions for the non-LLM and LLM approaches are provided in **Appendix 6**, and the prompts for LLM fine-tuning and direct inference are provided in **Appendix 8**.

Combining two feature sets, two silver-label types, and five modeling approaches—three non-LLM approaches, LLM inference after fine-tuning, and LLM inference without fine-tuning—yielded 20 computable phenotyping algorithms (2 × 2 × 5) for internal validation on the test set (**Figure 1**).

### Internal validation against manual labels

The test set included 150 cases whose VTE status was determined by manual review of imaging reports, providing the gold labels for internal validation. It also included 344 non-cases matched to these 150 cases. These non-cases were considered true non-cases based on the absence of VTE-related diagnostic codes, imaging studies, and terms in their clinical notes.

We evaluated accuracy, which measures overall classification performance; positive predictive value (PPV), which reflects the reliability of positive predictions; recall (sensitivity), which measures the proportion of true VTE cases correctly identified; F1 score, which is the harmonic mean of precision (PPV) and recall; area under the receiver operating characteristic curve (AUROC), which measures discrimination between cases and non-cases; and area under the precision–recall curve (AUPRC), which summarizes the tradeoff between precision and recall across classification thresholds. We calculated percentile-based 95% confidence intervals from 10,000 bootstrap samples of patients.^40,41^ We also recorded computational time and GPU resource consumption for all algorithms. To assess feature importance in the non-LLM models, we calculated the mean absolute SHAP value for each feature.^42^ Details of the SHAP calculations are provided in **Appendix 11**.

To get the predicted label and the corresponding probability for non-LLMs, we used the *predict* and *predict_proba* functions from the Python *sklearn.pipeline* package. For LLMs, we obtained the model prediction by using the formatted input system prompt (**Appendix 8)** and using regular expressions to extract the corresponding information from the model output (i.e., VTE Yes/No). For LLM prediction probabilities, we obtained the log probability of the label token (i.e., Yes/No), which is supported by the vLLM package used for LLM inference in this study, and converted it to standard probability by applying exponential functions.^43,44^

### Sensitivity Analysis

To investigate whether the LLM selected will meaningfully impact the quality of the generated LLM silver labels, we performed a sensitivity analysis by using two LLMs that achieved the lowest accuracy and the lowest PPV in the 50-case validation set to generate the LLM silver labels and compared the performance against the models trained using the LLM silver labels generated by the best-performing LLM.

### Ethics Approval and Consent to Participate

This Sentinel project is a public health surveillance activity conducted under the authority of the Food and Drug Administration and, accordingly, is not subject to Institutional Review Board oversight.^45–47^ Mass General Brigham independently reviewed the project and granted an IRB exemption.

### Use of generative AI

The authors acknowledge the use of ChatGPT to assist with grammar checking and language editing of the manuscript. No AI tool was used in the study design, data collection, data analysis, interpretation of results, or generation of scientific conclusions.

## Results

### Initial phenotype identification

We assembled a base cohort of 324,894 adults aged 18 years or older who had at least one recorded encounter in the Mass General Brigham (MGB) EHR system after October 1, 2015, and before December 31, 2020, and at least 6 months of continuous prior enrollment in Medicare or Medicaid. From this cohort, 23,537 patients with at least one ICD-10 code for VTE (**Appendix 2**) were identified as bronze-label cases. Among these, 11,821 met the composite silver label definition based on claims or EHR criteria: 9,297 met the claims-based definition, 5,314 met the EHR-based definition, and 2,790 met both definitions. A matched sample of 140,791 observations was created for feature accrual, consisting of 23,537 bronze-label cases and 117,254 non-cases matched on age, sex, and care setting.

Of these initially identified cases and non-cases, we focused on the subset of 4,239 bronze-label cases with VTE imaging reports available and their 11,441 matched non-cases with free-text EHR available and used this cohort for performance comparison between the composite silver and the LLM silver labels.

Matched non-cases were not required to have imaging reports available; they were directly assigned a VTE label of 0, and their clinical notes were not submitted to LLMs for silver-label generation. Of the 4,239 bronze-label cases, LLMs identified 2,580 as LLM silver-label cases based on processing of imaging report text. **Appendix 1** provides baseline characteristics of the study samples used for model training (n = 15,680) and testing (n = 494), stratified by case status (bronze, silver, or gold) and non-case status.

### Feature accrual

We identified a total of 33,733 candidate features across all data sources, of which 2,501 were retained for modeling. From structured claims data, features were identified using all recorded information in the feature assessment window for cases and non-cases, and features more frequently present in cases were retained: ICD diagnosis codes (15,878 identified; 1,365 retained), NDCs (8,185; 326), CPT codes (4,749; 667), and ICD procedure codes (4,817; 59). The AFEP process identified 104 CUIs present across more than three knowledge source articles. After manual review, 84 were retained as clinically relevant features for VTE. Details about the 84 CUIs can be found in **Appendix 2**.

### LASSO feature selection

Out of the 2,501 retained features, when using the composite silver label as reference, LASSO with 10-fold cross-validation eventually selected 24 claims-only features (9 diagnosis codes, 2 procedure codes, 10 CPT codes, and 3 NDCs) and 17 claims and EHR features (1 diagnosis code, 4 CPT codes, 3 NDCs, and 9 CUIs). When using the LLM silver label as reference, LASSO selected 31 claims-only features (19 diagnosis codes, 8 CPT codes, and 4 NDCs) and 25 claims and EHR features (10 diagnosis codes, 8 CPT codes, 3 NDCs, and 4 CUIs). Details about each group of selected features are available in **Appendix 3**.

### LLM for silver label generation

We evaluated 9 LLMs on the validation set. The prompt is available in **Appendix 7**. We found that 5 LLMs (Qwen3.6-27B with both the thinking mode on and off) achieved 100.00% accuracy on the validation set, so we selected the most recent LLM, Qwen3.6-27B with the thinking mode on, as the best-performing LLM to generate the LLM silver label for training set patients. For sensitivity analysis, we selected the two worst-performing LLMs on accuracy and PPV: Qwen3-Next-80B-A3B-Thinking (92.00% accuracy, 92.86% PPV) and Llama-3.3-70B-Instruct (94.00% accuracy, 90.32% PPV). The detailed results on the validation set of all LLMs are available in **Appendix 9**. As a baseline comparison, our composite (claims and EHR) silver approach achieved 62.00% accuracy and 60.00% PPV on the 50-case validation set (**Appendix 9**). Individually, the claims-based silver label achieved 62.00% accuracy and 66.67% PPV, and the EHR-based label achieved 62.00% accuracy and 61.54% PPV on the same validation set (**Appendix 9**). Therefore, the low performance of the composite silver label was more driven by the EHR component. This further emphasizes the contribution of using LLMs and higher-quality data (imaging reports) to generate silver labels.

### Model performance

**Figure 2** presents model performance on the test set, with panel (a) showing PPV and accuracy across probability thresholds evaluated in increments of 0.0001, and panel (b) showing AUROC and AUPRC. We observed that non-LLM models trained on LLM silver labels, especially when including claims + EHR features, had higher PPV at higher probability thresholds. Among non-LLM models, overall accuracy and AUROC remained consistently high for all models, whereas AUPRC generally favored models trained on LLM silver labels over models trained on composite silver labels. Direct LLM inference, with or without fine-tuning, achieved lower PPV and accuracy than the non-LLM models. The LLM output probabilities were concentrated near 1, consistent with previously reported overconfidence in probabilities derived from LLM token logits.^48,49^ Even a threshold increment of 0.0001 therefore revealed little variation in their classification performance.

**Figure 2.**
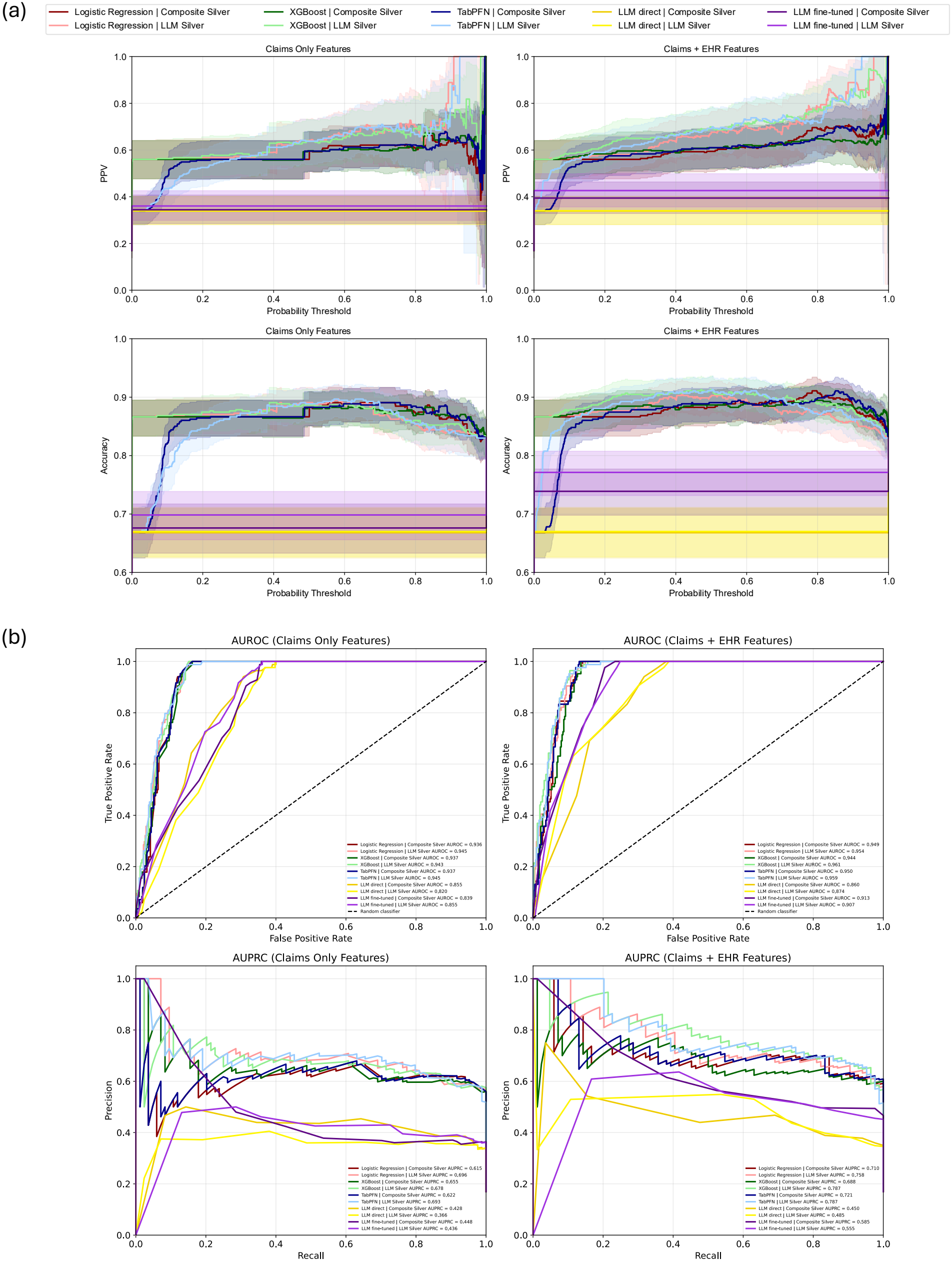
Model performance on the test set, evaluated on (a) PPV and Accuracy, and (b) AUROC and AUPRC under the claims-only and the claims and EHR features. The light-colored lines indicate the performance of models trained on the LLM silver labels, and the dark-colored lines indicate the performance of models trained on the composite silver labels. The shaded areas indicate the 95% confidence interval of the metrics.

**Appendix 10** reports all metrics-PPV, recall, F1 score, AUROC, and AUPRC-along with 95% CI for the full test set (N = 494) and separately for outpatient (N = 252) and inpatient (N = 242) events. We reported these results for two alternative probability thresholds: 50% and 80%, corresponding to two scenarios when higher recall and higher PPV are desired, respectively. At the 80% probability threshold, switching from composite to LLM-derived silver labels for model training increased PPV by 4.51 to 9.44 percentage points for models using claims-only features and by 5.70 to 11.55 percentage points for models incorporating both claims and EHR features; with the best-performing model (logistic regression) achieving an overall PPV of 78.38% (95% CI 65.71-90.70%). The corresponding reductions in recall ranged from 36.91 to 53.57 percentage points for claims-only models and from 33.33 to 47.62 percentage points for claims + EHR models, with these reductions driven primarily by notably lower recall among outpatient events.

### Computational Resources

**Table 1** summarizes execution time and GPU memory consumption for models using claims and EHR features and LLM-generated silver labels. We report this configuration because resource consumption was of similar magnitude across feature configurations for each model. The reported values reflect the observed execution times and resource consumption under the study settings; these may vary across runs and with the configuration of the fine-tuning and inference packages, ms-swift and vLLM.

**Table 1.** Execution time and GPU VRAM consumption of different models trained on the claims and EHR features and the LLM-generated silver labels.

| **Model** | **Training / Fine-tuning Time (s)** | **Inference Time (s)** | **Total Time (s)** | **Total GPU VRAM Consumption (GB)** |
|---|---|---|---|---|
| Logistic Regression | 0.038 | 0.005 | 0.043 | 0 |
| XGBoost | 2.560 | 0.011 | 2.571 | 0.506 |
| TabPFN | 1.792 | 5.450 | 7.242 | 2.885 |
| Qwen3.6-27B (direct inference) | 0 | 48.845 | 48.845 | 53.360 |
| Qwen3.6-27B (fine-tuning) | 3152 | 69.054 | 3221.054 | 53.360 |

Footnote: “Training / Fine-tuning Time (s)” indicates the execution time of training (for non-LLMs) or fine-tuning (for LLMs) the model on the training set. “Inference Time (s)” is the execution time of model inference on the test set. “Total Time (s)” is the sum of “Training / Fine-tuning Time (s)” and “Inference Time (s)”. “Total GPU VRAM Consumption (GB)” indicates the maximum VRAM usage of all GPUs summed together throughout the training and inference process.

Logistic regression required 0.038 seconds for training and 0.005 seconds for inference, totaling 0.043 seconds, without GPU use. XGBoost and TabPFN required total execution times of 2.571 and 7.242 seconds and maximum GPU memory usage of 0.506 and 2.885 GB, respectively. Direct inference with Qwen3.6-27B required 48.845 seconds and 53.360 GB of GPU memory. LoRA fine-tuning required 3,152 seconds, followed by 69.054 seconds for inference, totaling 3,221.054 seconds, with maximum GPU memory usage of 53.360 GB. Thus, the LLM approaches required greater execution time and GPU memory than the non-LLM models, particularly when fine-tuning was included.

### Explainability

We assessed feature importance in the three non-LLM models by calculating the mean absolute SHAP value for each LASSO-selected feature. **Figure 3** presents the results for models trained with claims and EHR features using LLM-generated silver labels.

**Figure 3.**
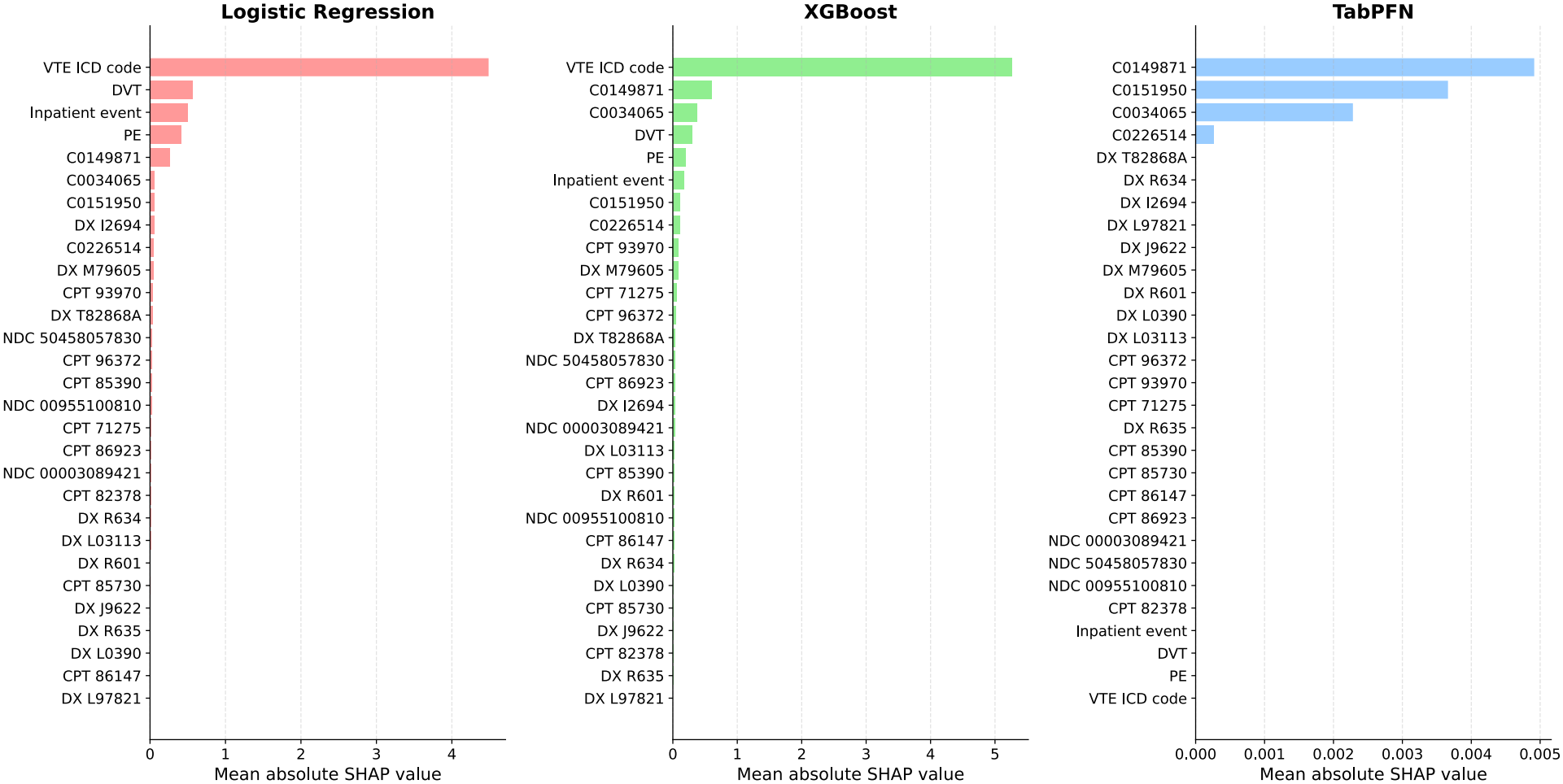
The mean absolute SHAP value of all selected claims and EHR features on the LLM-generated silver label of the non-LLMs. The features are ranked by their mean absolute SHAP value. Higher values indicate higher importance in the model’s decision. Please note that SHAP values across the three models are not directly comparable due to the use of different explainer algorithms. For English translations of the features, please refer to **Appendix 3d**.

Logistic regression and XGBoost showed similar feature rankings, with both assigning the highest importance to the VTE ICD diagnosis code. Both models also ranked having specific ICD codes for PE or DVT, as well as an indicator of whether those VTE events were observed in the inpatient settings, as important features. Other highly ranked features were primarily EHR-derived concept unique identifiers (CUIs), particularly C1049871 (DVT) and C0034065 (PE).

For TabPFN, we observed somewhat distinct patterns with VTE, PE, or DVT ICD codes as well as inpatient flags all having mean absolute SHAP values of zero. We hypothesize that this pattern may reflect TabPFN’s distinct model architecture and pretraining on synthetic tabular data, which may influence how it uses features during VTE classification. EHR-derived CUIs ranked highest in TabPFN, with C1049871 (DVT) followed by C0151950 (deep thrombophlebitis), C0034065 (PE), and C0226514 (structure of deep vein). The reported mean absolute SHAP values for logistic regression and XGBoost were several orders of magnitude larger than those for TabPFN; these differences may reflect the different explainer implementations described in **Appendix 11** and differences in model structure.

### Sensitivity Analysis

To check if the performance improvement when training on the LLM-generated silver labels is subject to specific LLMs, we conducted a sensitivity analysis by selecting two worst-performing models on the validation set: Qwen3-Next-80B-A3B-Thinking and Llama-3.3-70B-Instruct, and used these models to generate LLM silver labels. **Figure 4** shows the PPV and accuracy of the TabPFN model trained on the two models, together with Qwen3.6-27B (thinking mode on), the best-performing model on the validation set. We found no significant difference in performance between models trained on the three LLMs, indicating that the performance gain on the LLM-generated silver label is generalizable.

**Figure 4.**
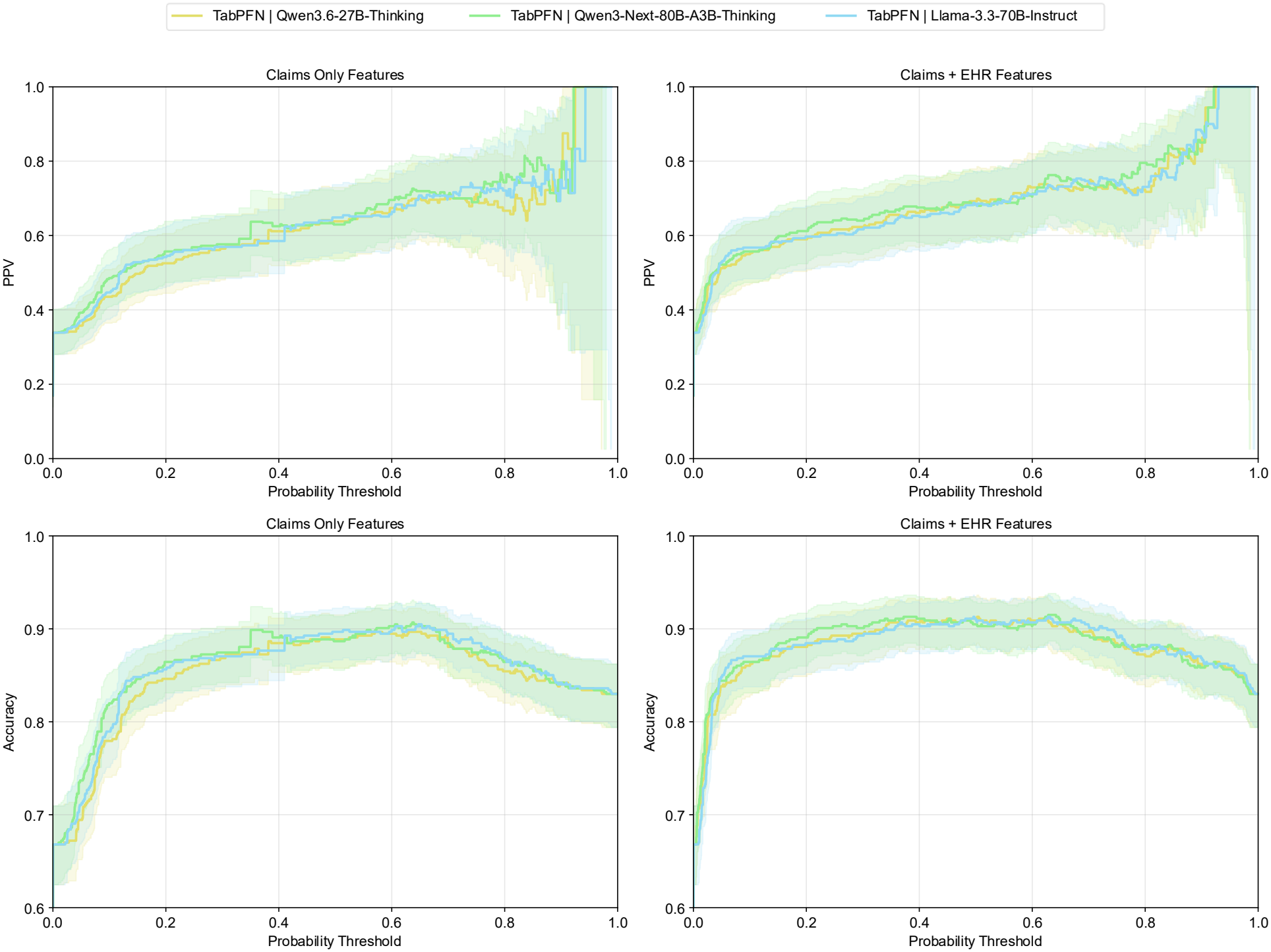
TabPFN performance on the test set, trained on the silver labels generated by Qwen3.6-27B, Qwen3-Next-80B-A3B-Thinking, and Llama-3.3-70B-Instruct, evaluated on PPV and Accuracy under the claims-only and the claims and EHR features. The shaded areas indicate the 95% confidence interval of the metrics.

## Discussion

In this study, we developed and internally validated computable phenotyping algorithms for incident VTE within the FDA Sentinel Real World Evidence Data Enterprise by integrating LLMs at different stages of the PhenoSCALE framework. LLM interpretation of imaging reports achieved high agreement with manually adjudicated labels in the model-selection sample. Using these LLM-generated silver labels for non-LLM model development yielded higher PPV and numerically higher discrimination than using composite silver labels, but these gains were accompanied by lower recall, particularly at the 80% probability threshold. Direct LLM classification of patient profiles constructed from claims and EHR-derived features, with or without fine-tuning, achieved lower PPV and accuracy than the non-LLM approaches.

Our study has several implications for clinical research focusing on VTE identification from routinely collected healthcare data in the absence of imaging reports. We acknowledge that accurate ascertainment of VTE remains challenging in population-based insurance claims data sources because diagnosis codes may reflect suspected disease, rule-out evaluations, prior history, or coding practices that are not tightly aligned with confirmed acute events. This challenge was evident in the validation results, where the PPV, even with the LLM-generated silver labels and EHR features added, was in the range of 71-79% for the non-LLM models at the 80% probability threshold, indicating that some misclassification persists. We also acknowledge that there is a critical limitation of suboptimal identification of outpatient VTE events in routinely collected healthcare data. In a prior validation study, a PPV of 30% was reported for outpatient VTE events identified based on ICD codes alone.^50^ Our algorithm performs much better on this task with a PPV of ∼70% for claims-only features and ∼80% for claims + EHR features for outpatient VTE events at the 80% probability threshold; however, this comes at a cost of low recall. Depending on the intended use cases, investigators may want to pick a probability cutoff that favors PPV or recall. For postmarketing drug safety surveillance studies where VTE is a rare outcome (e.g., studies evaluating VTE as a safety outcome for oral contraceptives), phenotyping algorithms with higher PPV could ensure lower bias in relative treatment effect estimates, assuming the misclassification is non-differential between exposure groups.^51^ For epidemiological investigations where the goal is assessing incidence and prevalence of VTE, algorithms with higher recall may be warranted to avoid substantial underestimation.

From a workflow perspective, this study demonstrates the feasibility of semi-automated phenotype development with limited manual feature engineering. PhenoSCALE identified more than 33,000 candidate features and used staged filtering and LASSO selection to retain a compact set for modeling. Building on previous phenotype-validation approaches using rule-based definitions and supervised learning,^52,53^ we evaluated logistic regression, XGBoost, and a tabular foundation model alongside direct and fine-tuned LLM approaches. The differing results across tasks emphasize the importance of assigning models to roles supported by empirical evaluation. Strong performance in interpreting imaging reports did not translate into strong performance when the LLM classified patient profiles represented by selected tabular features. This task dependence is consistent with biomedical NLP benchmarking in which conventional fine-tuned models outperformed zero-shot or few-shot LLMs on many evaluated tasks.^54^

Computational resources and inference speed provide a separate rationale for using LLMs during label generation and deploying non-LLM models for subsequent classification. Concentrating LLM computation in phenotype development could make repeated classification more practical in health systems with limited computing capacity. The trained non-LLM models, on the other hand, provide opportunities for auditing predictions through regression coefficients and model-specific feature attribution. These approaches can help investigators examine whether classifications depend on clinically plausible features, although feature attribution does not establish causal relationships or fully explain a complex model. Deploying a classifier that returns a probability or label also avoids generating free-text explanations that could contain unsupported clinical statements.^54^

This study has several strengths. The linked claims–EHR data allowed evaluation of claims-only and EHR-enriched feature sets within the same population, and comparisons between silver-label approaches used the same imaging-report-available cohort. The bronze, silver, and gold labeling strategy represents a practical approach to developing phenotypes when extensive manual annotation is infeasible. Manual review of imaging-supported candidate events provided a clinically meaningful reference standard. We also evaluated complementary performance measures, computational requirements, and model-specific feature attributions. Sensitivity analyses using labels generated by three selected LLMs provided additional information about dependence on the label-generating model, although they do not establish generalizability to all LLMs or phenotypes.

Several limitations warrant consideration. First, this was an internal validation study at a single health system using linked Medicare and Medicaid data. Performance may differ across institutions, patient populations, payer settings, and documentation practices. Second, manual adjudication covered 200 ICD-coded candidate events with available imaging reports, of which 50 were used for LLM selection, and 150 were reserved for final evaluation alongside 344 matched non-cases. This limited sample constrained precision, particularly for subgroup analyses and higher classification thresholds. Perfect accuracy in the small model-selection sample should not be interpreted as evidence that the generated silver labels are error-free. Third, requiring available imaging reports for candidate-event labeling and adjudication creates potential selection and verification bias. Patients who undergo imaging may have greater clinical suspicion of VTE and differ from ICD-coded patients without imaging in disease severity, diagnostic work-up, and healthcare utilization. Available reports may also depend on where care was delivered and how completely it was captured. Consequently, the evaluated sample may not represent all ICD-coded VTE patients. Fourth, certain design choices employed in this study may explain some performance differences we observed between LLM-based and claims-EHR-derived composite silver labels.

Specifically, LLMs reviewed imaging reports containing relatively focused diagnostic evidence, whereas NLP-derived composite silver labels were extracted from broader clinical notes in addition to the imaging reports, which may contain potentially ambiguous, historical, or less specific information. The rationale for using a broader set of clinical notes for silver label creation through NLP was to reflect typical practice in contemporary literature;^55,56^ however, we note that this design choice may have conferred an advantage to the LLM-based silver labels. On the contrary, the composite silver label- which is defined by anticoagulant dispensing within 30 days of the index date- may show overoptimism in performance because of a feature-label circularity where anticoagulant NDC codes are used as candidate features to predict the silver label. This circularity does not affect the LLM-silver-label models, whose labels are derived from imaging report review and are independent of anticoagulant dispensing. Finally, selecting VTE as the example phenotype may favor an approach centered on imaging-report interpretation. VTE has relatively straightforward clinical criteria, yet reliable phenotyping often requires EHR information beyond diagnosis codes. The fitness-for-purpose assessment framework emphasizes that clinical complexity and data requirements differ across outcomes.^8^ Our findings may therefore not extend to phenotypes requiring longitudinal interpretation, integration of multiple data sources, or exclusion of numerous alternative diagnoses.

Our findings suggest that integrating LLMs to create high-quality silver labels for training computable phenotypes in a semi-automated framework was beneficial in improving model performance. We also observed that direct LLM classification of patient profiles constructed from claims and EHR-derived features, with or without fine-tuning, had suboptimal performance and significantly higher computational cost. Overall, our results highlight that, for public health applications such as large-scale surveillance of safety endpoints using claims and EHR data, the greatest value of LLMs may lie not in replacing conventional predictive models, but in improving the quality of the data used to train them. Strategically integrating LLMs into existing phenotyping workflows may therefore offer a more computationally efficient and scalable approach than relying on LLMs for end-to-end classification.

## Author contribution

B.G. conducted the experiments and analyzed the results. R.D. and J.L designed and supervised this study. R.D., J.Y, and B.G. drafted the initial manuscript. J.L and R.P developed software codes for feature identification through PhenoSCALE. A.L manually reviewed the automatically identified codes for clinical relevance. H.P and M.M manually reviewed VTE imaging reports. All authors revised, read, and approved the manuscript.

## Acknowledgements

This project was supported by Task Order 75F40125F19015 under Master Agreement 75F40119D10037 from the US Food and Drug Administration (FDA). FDA coauthors reviewed the study protocol, statistical analysis plan, and the manuscript for scientific accuracy and clarity of presentation. Representatives of the FDA reviewed a draft of the manuscript for presence of confidential information and accuracy regarding statement of any FDA policy. The views expressed are those of the authors and not those of the US FDA.

## Data availability

The EHR and claims data used in this study contain PHI and cannot be shared due to Mass General Brigham regulations.

## Code availability

The code used to conduct the analyses presented in this study is available from the corresponding author upon reasonable request.

