## Supporting Material for "Integrating Large Language Models and Machine Learning for Venous Thromboembolism Phenotyping Using Notes and Claims"

### Table of Contents



- Appendix 1: Baseline characteristics of the study sample ... 2
- Appendix 2: VTE-related ICD codes and CUIs ... 3
- Appendix 3: Features selected by the LASSO regression model ... 5
  - Appendix 3a: Selected claims-only features on the composite silver labels ... 5
  - Appendix 3b: Selected claims and EHR features on the composite silver labels ... 6
  - Appendix 3c: Selected claims-only features on the LLM silver labels ... 6
  - Appendix 3d: Selected claims and EHR features on the LLM silver labels ... 7
- Appendix 4. Dataset creation illustration ... 8
  - Appendix 4a. Bronze events from base cohort ... 8
  - Appendix 4b. Silver and gold events from bronze events ... 9
  - Appendix 4c. Matching non-cases with risk set sampling ... 9
  - Appendix 4d. Claims-based feature accrual ... 10
  - Appendix 4e. EHR-based feature accrual ... 10
- Appendix 5. LLM information ... 10
- Appendix 6. Parameter settings and package version ... 11
  - Appendix 6a. LLM inference ... 11
  - Appendix 6b. Parameter setting and package version for LLM fine-tuning ... 12
  - Appendix 6c. Parameter setting and package version for non-LLMs ... 21
- Appendix 7. Prompt for LLM selection and LLM silver label generation ... 22
- Appendix 8. Prompt for LLM fine-tuning and direct inference ... 22
  - Appendix 8a. Claims Only Features ... 22
  - Appendix 8b. Claims and EHR Features ... 23
- Appendix 9. Performance of the rule-based approach and LLMs on the validation set ... 24
- Appendix 10. Model Performances ... 25
- Appendix 11. SHAP value calculation ... 28

### Appendix 1: Baseline characteristics of the study sample

| | Training sample | | | | | | Testing sample | |
|---|---|---|---|---|---|---|---|---|
| **Variable** | **Cases (Bronze)** | **Non-cases** | | **Cases (LLM Silver)** | **Non-cases** | | **Cases (Gold)** | **Non-cases** |
| Number of cases | 4239 | 11441 | | 2580 | 13100 | | 84 | 410 |
| **Demographics** | | | | | | | | |
| Age (mean(std)) | 69(15.5) | 68.4(15.6) | | 69.5(15.3) | 68.3(15.6) | | 71.2(14.6) | 66.9(15.7) |
| Female sex | 2324(54.8) | 6317(55.2) | | 1356(52.6) | 7285(55.6) | | 35(41.7) | 211(51.5) |
| Hispanic ethnicity | 105(2.5) | 304(2.7) | | 68(2.6) | 341(2.6) | | 1(1.2) | 14(3.4) |
| Black race | 354(8.4) | 673(5.9) | | 235(9.1) | 792(6) | | 10(11.9) | 29(7.1) |
| White race | 3374(79.6) | 9169(80.1) | | 2026(78.5) | 10517(80.3) | | 68(81) | 326(79.5) |
| **VTE risk factors** | | | | | | | | |
| Cancer | 1897(44.8) | 3051(26.7) | | 1231(47.7) | 3717(28.4) | | 39(46.4) | 123(30) |
| Major bleeding | 1796(42.4) | 1995(17.4) | | 1125(43.6) | 2666(20.4) | | 35(41.7) | 126(30.7) |
| Atrial fibrillation | 1130(26.7) | 1797(15.7) | | 675(26.2) | 2252(17.2) | | 24(28.6) | 84(20.5) |
| Myocardial Infarction | 388(9.2) | 288(2.5) | | 246(9.5) | 430(3.3) | | 9(10.7) | 28(6.8) |
| Acute coronary syndrome/ unstable angina | 278(6.6) | 231(2) | | 190(7.4) | 319(2.4) | | 4(4.8) | 16(3.9) |
| Prosthetic heart valve | 144(3.4) | 222(1.9) | | 94(3.6) | 272(2.1) | | 2(2.4) | 12(2.9) |
| Stroke or Transient ischemic attack | 680(16) | 712(6.2) | | 440(17.1) | 952(7.3) | | 14(16.7) | 42(10.2) |
| Hypertension | 3258(76.9) | 7022(61.4) | | 1968(76.3) | 8312(63.5) | | 68(81) | 268(65.4) |
| Heart failure | 1157(27.3) | 1330(11.6) | | 686(26.6) | 1801(13.7) | | 24(28.6) | 83(20.2) |
| Heritable thrombophilia | 115(2.7) | 28(0.2) | | 68(2.6) | 75(0.6) | | 1(1.2) | 7(1.7) |
| Antiphospholipid syndrome | 34(0.8) | 20(0.2) | | 17(0.7) | 37(0.3) | | 0(0) | 0(0) |
| Concurrent use of aspirin + anticoagulants | 17(0.4) | 8(0.1) | | 11(0.4) | 14(0.1) | | 0(0) | 2(0.5) |
| Smoking | 2074(48.9) | 2786(24.4) | | 1275(49.4) | 3585(27.4) | | 40(47.6) | 146(35.6) |
| Obesity | 1004(23.7) | 1597(14) | | 590(22.9) | 2011(15.4) | | 21(25) | 64(15.6) |
| Liver disease | 693(16.3) | 756(6.6) | | 414(16) | 1035(7.9) | | 9(10.7) | 45(11) |
| Chronic kidney disease | 333(7.9) | 480(4.2) | | 208(8.1) | 605(4.6) | | 4(4.8) | 20(4.9) |
| Dialysis or liver transplant | 223(5.3) | 251(2.2) | | 149(5.8) | 325(2.5) | | 6(7.1) | 16(3.9) |
| Coagulopathy | 955(22.5) | 477(4.2) | | 604(23.4) | 828(6.3) | | 20(23.8) | 56(13.7) |
| Surgery (within 4 weeks) | 1228(29) | 357(3.1) | | 763(29.6) | 822(6.3) | | 23(27.4) | 47(11.5) |
| Hospital admission (within 4 weeks) | 2841(67) | 913(8) | | 1838(71.2) | 1916(14.6) | | 65(77.4) | 139(33.9) |

### Appendix 2: VTE-related ICD codes and CUIs

Below is the list of International Classification of Diseases, Tenth Revision, Clinical Modification (ICD-10-CM) codes considered VTE-related[1].

| **ICD Code** | **Description** |
| --- | --- |
| I26.0, I26.02, I26.09, I26.9, I26.92, I26.99 | Pulmonary Embolism (PE) |
| I80.10, I80.11, I80.12, I80.13, I80.201, I80.201, I80.203, I80.209, I80.211, I80.212, I80.213, I80.219, I80.221, I80.222, I80.223, I80.229, I80.231, I80.232, I80.233, I80.239, I80.291, I80.292, I80.293, I80.299, I80.3, I82.401, I82.402, I82.403, I82.409, I82.411, I82.412, I82.413, I82.419, I82.421, I82.422, I82.423, I82.429, I82.431, I82.432, I82.433, I82.439, I82.441, I82.442, I82.443, I82.449, I82.491, I82.492, I82.493, I82.499, I82.4y1, I82.4y2, I82.4y3, I82.4y9, I82.4z1, I82.4z2, I82.4z3, I82.4z9 | Lower extremity Deep Vein Thrombosis (DVT) |
| I82.210, I82.290, I82.601, I82.602, I82.603, I82.609, I82.621, I82.622, I82.623, I82.629, I82.a11, I82.a12, I82.a13, I82.a19, I82.b11, I82.b12, I82.b13, I82.b19, I82.c11, I82.c12, I82.c13, I82.c19 | Upper extremity DVT |
| I80.8, I80.9, I81, I82.0, I82.1, I82.220, 182.3, I82.890, I82.90 | Other DVT |

Below are the concept unique identifiers (CUIs) that are considered VTE-related after human review. The rows are sorted by CUIs in ascending order.

| **CUI** | **Description** |
| --- | --- |
| C0002978 | angiogram |
| C0003280 | Anticoagulants |
| C0003842 | Arteries |
| C0004048 | Inspiration function |
| C0005615 | Birth |
| C0005767 | Blood |
| C0005778 | Blood coagulation |
| C0005823 | Blood Pressure |
| C0005847 | Blood Vessel |
| C0006826 | Malignant Neoplasms |
| C0008031 | Chest Pain |
| C0009450 | Communicable Diseases |
| C0010200 | Coughing |
| C0010957 | Tissue damage |
| C0011923 | Diagnostic Imaging |
| C0013404 | Dyspnea |
| C0013922 | Embolism |
| C0014939 | Estrogens |
| C0015259 | Exercise |
| C0015385 | Limb structure |
| C0016018 | Fibrinolytic Agents |
| C0018787 | Heart |
| C0018801 | Heart failure |

| | |
| --- | --- |
| C0019080 | Hemorrhage |
| C0019932 | Hormones |
| C0020538 | Hypertensive disease |
| C0020542 | Pulmonary Hypertension |
| C0021368 | Inflammation |
| C0024109 | Lung |
| C0025344 | Menstruation |
| C0026606 | Physical activity |
| C0026649 | Movement |
| C0026845 | Muscle |
| C0027051 | Myocardial Infarction |
| C0028754 | Obesity |
| C0028778 | Obstruction |
| C0030193 | Pain |
| C0030797 | Pelvis |
| C0031545 | Venography - procedure |
| C0032961 | Pregnancy |
| C0034065 | Pulmonary Embolism |
| C0038454 | Cerebrovascular accident |
| C0038999 | Swelling |
| C0039070 | Syncope |
| C0039866 | Thigh structure |
| C0040038 | Thromboembolism |
| C0040053 | Thrombosis |
| C0040802 | travel |
| C0041618 | Ultrasonography |
| C0042449 | Veins |
| C0042487 | Venous Thrombosis |
| C0060323 | Fibrin fragment D |
| C0079595 | Imaging Techniques |
| C0087086 | Thrombus |
| C0087111 | Therapeutic procedure |
| C0149871 | Deep Vein Thrombosis |
| C0151950 | Deep thrombophlebitis |
| C0199176 | Prophylactic treatment |
| C0206655 | Alveolar rhabdomyosarcoma |
| C0220870 | Lightheadedness |
| C0226514 | Structure of deep vein |
| C0231683 | Gait normal |
| C0231835 | Tachypnea |
| C0231881 | Pulmonary resonance |

| | |
|---|---|
| C0232338 | Blood flow |
| C0233324 | Term Birth |
| C0234233 | Sore to touch |
| C0241889 | Family history |
| C0262926 | Medical History |
| C0332575 | Redness |
| C0446516 | Upper arm |
| C0460139 | Pressure (finding) |
| C0556614 | Thinners |
| C0558145 | Skin appearance normal (finding) |
| C0565514 | Compression procedure |
| C0677490 | Pulmonary angiogram |
| C0700589 | Contraceptive methods |
| C0817096 | Chest |
| C1123023 | Skin |
| C1140621 | Leg |
| C1283786 | Entire blood vessel |
| C1305866 | Weighing patient |
| C2364135 | Actual Discomfort |
| C3263723 | Traumatic injury |

#### Appendix 3: Features selected by the LASSO regression model

Below are the features selected by the LASSO regression model. Please note that the English translation of the code under the “Description” column is also the one used during tabular information conversion for LLM inference and fine-tuning.

##### Appendix 3a: Selected claims-only features on the composite silver labels

| Code Type | Code | Description |
|---|---|---|
| DX | J90 | PLEURAL EFFUSION NOT ELSEWHERE CLASSIFIED |
| DX | R590 | LOCALIZED ENLARGED LYMPH NODES |
| DX | T82868A | THROMBOSIS D/T VASC PROS DEVC IMPL & GFT INITIAL |
| DX | R42 | DIZZINESS AND GIDDINESS |
| DX | Z7901 | LONG TERM CURRENT USE OF ANTICOAGULANTS |
| DX | Z4682 | ENCOUNTER FITTING & ADJUST NON-VASCULAR CATHETER |
| DX | J181 | LOBAR PNEUMONIA UNSPECIFIED ORGANISM |
| DX | K5901 | SLOW TRANSIT CONSTIPATION |
| DX | D689 | COAGULATION DEFECT, UNSPECIFIED |
| PX | 30233N1 | TRANSFUSION NONAUTO RED BLD CELLS PERIPH VN PERQ |
| PX | 02HV33Z | INSERTION INFUSION DEVC SUPERIOR VENA CAVA PERQ |

| | | |
|---|---|---|
| CPT | 93308 | ECHO TRNSTHORAC REAL-TIME; F/U-LTD |
| CPT | 93970 | DUPLEX SCAN-EXTREM VEINS; CMPL |
| CPT | 36556 | INSRT NON-TUNNL CNTRL CVC; 5/> |
| CPT | 93312 | ECHO TRNSESOPH; W/PROBE PLCMT-REPRT |
| CPT | 96372 | THER/PROPH/DIAG INJ SC/IM |
| CPT | 85390 | FIBRINOLYSN/COAGULOPATHY SCREEN |
| CPT | 86147 | CARDIOLIPIN ANTIBODY EACH IG CLASS |
| CPT | 36620 | ART CATH-SAMPL-SEP PROC; PERQ |
| CPT | 99292 | CRITICAL CARE E&M; EA ADD 30 MIN |
| CPT | 88360 | MORPHOMTRIC ANALY TUMR IHC EA; MNL |
| NDC | 00955100810 | Low Molecular Weight Heparin: enoxaparin sodium 80 mg/.8mL subcutaneous injection |
| NDC | 50458057830 | Factor Xa Inhibitor: rivaroxaban 15 mg/1 oral tablet, film coated |
| NDC | 00003089421 | Factor Xa Inhibitor: apixaban 5 mg/1 oral tablet, film coated |

#### Appendix 3b: Selected claims and EHR features on the composite silver labels

| Code Type | Code | Description |
|---|---|---|
| DX | T82868A | THROMBOSIS D/T VASC PROS DEVC IMPL & GFT INITIAL |
| CPT | 93970 | DUPLEX SCAN-EXTREM VEINS; CMPL |
| CPT | 96372 | THER/PROPH/DIAG INJ SC/IM |
| CPT | 85390 | FIBRINOLYSN/COAGULOPATHY SCREEN |
| CPT | 36620 | ART CATH-SAMPL-SEP PROC; PERQ |
| NDC | 00955100810 | Low Molecular Weight Heparin: enoxaparin sodium 80 mg/.8mL subcutaneous injection |
| NDC | 50458057830 | Factor Xa Inhibitor: rivaroxaban 15 mg/1 oral tablet, film coated |
| NDC | 00003089421 | Factor Xa Inhibitor: apixaban 5 mg/1 oral tablet, film coated |
| CUI | C0003842 | Arteries |
| CUI | C0006826 | Malignant Neoplasms |
| CUI | C0013922 | Embolism |
| CUI | C0024109 | Lung |
| CUI | C0034065 | Pulmonary Embolism |
| CUI | C0040038 | Thromboembolism |
| CUI | C0042449 | Veins |
| CUI | C0087086 | Thrombus |
| CUI | C0149871 | Deep Vein Thrombosis |

#### Appendix 3c: Selected claims-only features on the LLM silver labels

| Code Type | Code | Description |
|---|---|---|
| DX | D62 | ACUTE POSTHEMORRHAGIC ANEMIA |
| DX | T451X5A | ADVERS EFF ANTINEOPLASTIC IMMUNOSUP RX INIT ENC |
| DX | N281 | CYST OF KIDNEY, ACQUIRED |
| DX | I208 | OTHER FORMS OF ANGINA PECTORIS |
| DX | T82868A | THROMBOSIS D/T VASC PROS DEVC IMPL & GFT INITIAL |
| DX | E46 | UNSPECIFIED PROTEIN-CALORIE MALNUTRITION |

| | | |
|---|---|---|
| DX | M79605 | PAIN IN LEFT LEG |
| DX | I2782 | CHRONIC PULMONARY EMBOLISM |
| DX | R579 | SHOCK, UNSPECIFIED |
| DX | I619 | NONTRAUMATIC INTRACEREBRAL HEMORRHAGE UNS |
| DX | I25118 | ASHD NATIVE COR ART W/OTH FORMS ANGINA PECTORIS |
| DX | L03113 | CELLULITIS OF RIGHT UPPER LIMB |
| DX | M25559 | PAIN IN UNSPECIFIED HIP |
| DX | T45515A | ADVERSE EFFECT ANTICOAGULANTS INITIAL ENCOUNTER |
| DX | R634 | ABNORMAL WEIGHT LOSS |
| DX | I2694 | MULT SUBSEG PULMON EMBOLI W/O ACUT COR PULMONALE |
| DX | J9622 | ACUTE CHRONIC RESPIRATORY FAILURE W/HYPERCAPNIA |
| DX | R635 | ABNORMAL WEIGHT GAIN |
| DX | J9383 | OTHER PNEUMOTHORAX |
| CPT | 71275 | CTA CHEST; W/ & W/O CONTRAST MAT |
| CPT | 93970 | DUPLEX SCAN-EXTREM VEINS; CMPL |
| CPT | 88309 | LEVEL VI - SURG PATH GROSS&MICRO EX |
| CPT | 96372 | THER/PROPH/DIAG INJ SC/IM |
| CPT | 85390 | FIBRINOLYSN/COAGULOPATHY SCREEN |
| CPT | 86147 | CARDIOLIPIN ANTIBODY EACH IG CLASS |
| CPT | 93321 | DOPPLER ECHO CONT WAVE; F/U-LTD |
| CPT | 86923 | COMPATIBILITY TEST ELECTRIC |
| NDC | 00955100810 | Low Molecular Weight Heparin: enoxaparin sodium 80 mg/.8mL subcutaneous injection |
| NDC | 50458057830 | Factor Xa Inhibitor: rivaroxaban 15 mg/1 oral tablet, film coated |
| NDC | 00003089421 | Factor Xa Inhibitor: apixaban 5 mg/1 oral tablet, film coated |
| NDC | 50458057930 | Factor Xa Inhibitor: rivaroxaban 20 mg/1 oral tablet, film coated |

#### Appendix 3d: Selected claims and EHR features on the LLM silver labels

| Code Type | Code | Description |
|---|---|---|
| DX | T82868A | THROMBOSIS D/T VASC PROS DEVC IMPL & GFT INITIAL |
| DX | M79605 | PAIN IN LEFT LEG |
| DX | R601 | GENERALIZED EDEMA |
| DX | L0390 | CELLULITIS, UNSPECIFIED |
| DX | L03113 | CELLULITIS OF RIGHT UPPER LIMB |
| DX | R634 | ABNORMAL WEIGHT LOSS |
| DX | I2694 | MULT SUBSEG PULMON EMBOLI W/O ACUT COR PULMONALE |
| DX | L97821 | NON-PRSS CHR ULCR OTH PART LT LW LEG BRKDWN SKN |
| DX | J9622 | ACUTE CHRONIC RESPIRATORY FAILURE W/HYPERCAPNIA |
| DX | R635 | ABNORMAL WEIGHT GAIN |
| CPT | 71275 | CTA CHEST; W/ & W/O CONTRAST MAT |
| CPT | 93970 | DUPLEX SCAN-EXTREM VEINS; CMPL |
| CPT | 96372 | THER/PROPH/DIAG INJ SC/IM |
| CPT | 85390 | FIBRINOLYSN/COAGULOPATHY SCREEN |
| CPT | 85730 | P T T; PLASMA/WHOLE BLOOD |

| | | |
|---|---|---|
| CPT | 86147 | CARDIOLIPIN ANTIBODY EACH IG CLASS |
| CPT | 86923 | COMPATIBILITY TEST ELECTRIC |
| CPT | 82378 | CARCINOEMBRYONIC ANTIGEN |
| NDC | 00955100810 | Low Molecular Weight Heparin: enoxaparin sodium 80 mg/.8mL subcutaneous injection |
| NDC | 50458057830 | Factor Xa Inhibitor: rivaroxaban 15 mg/1 oral tablet, film coated |
| NDC | 00003089421 | Factor Xa Inhibitor: apixaban 5 mg/1 oral tablet, film coated |
| CUI | C0034065 | Pulmonary Embolism |
| CUI | C0149871 | Deep Vein Thrombosis |
| CUI | C0151950 | Deep thrombophlebitis |
| CUI | C0226514 | Structure of deep vein |

### Appendix 4. Dataset creation illustration

Below are the figures that visualize how the VTE dataset was created.

#### Appendix 4a. Bronze events from base cohort

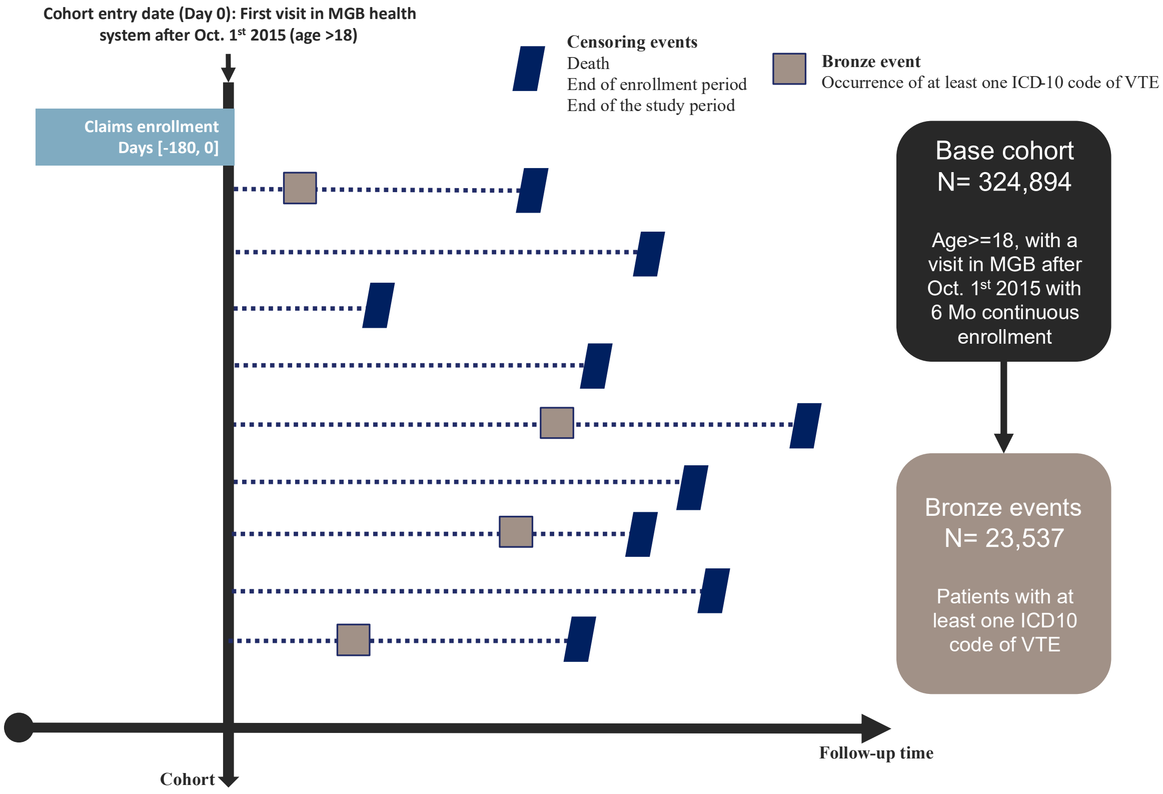

### Appendix 4b. Silver and gold events from bronze events

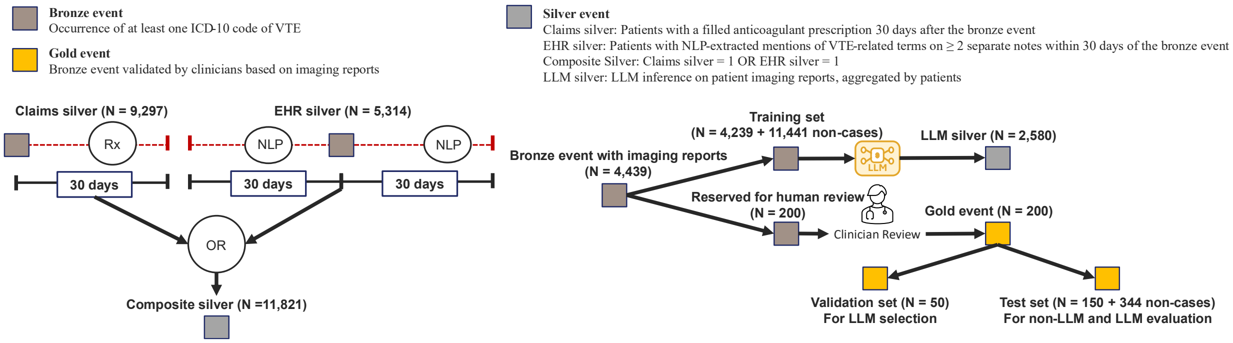


### Appendix 4c. Matching non-cases with risk set sampling

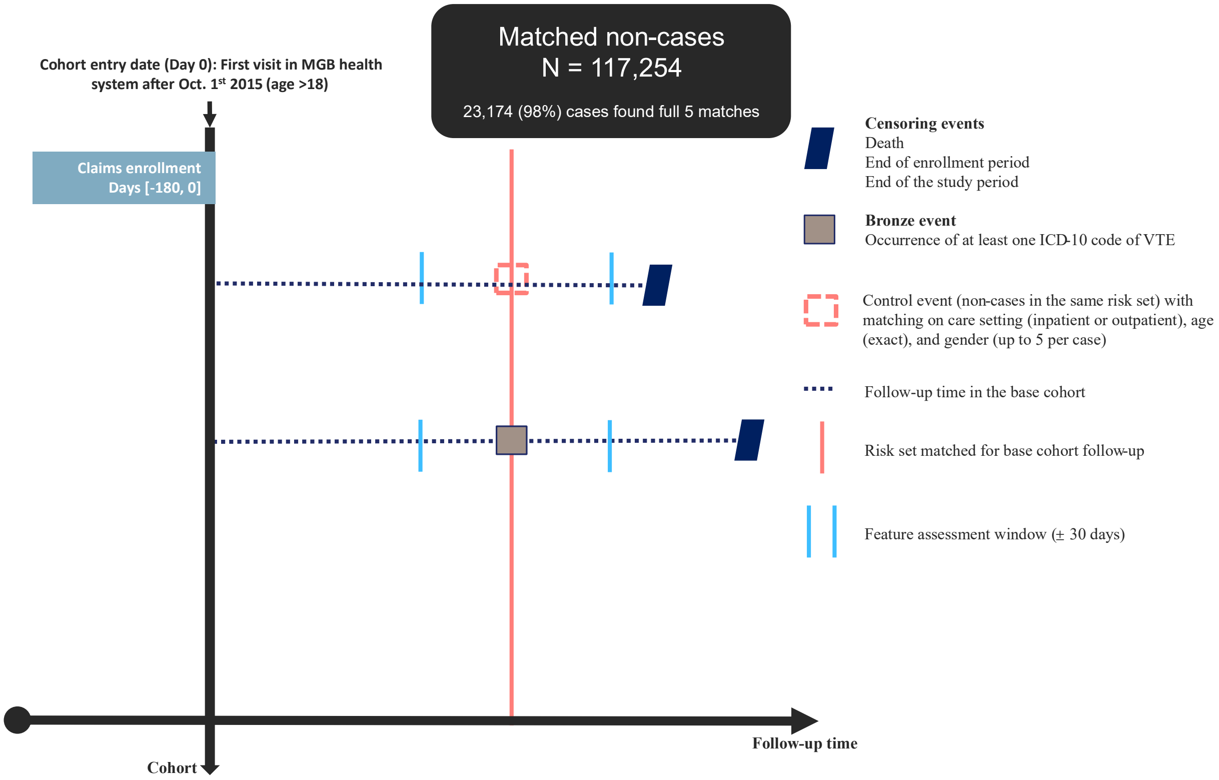

#### Appendix 4d. Claims-based feature accrual

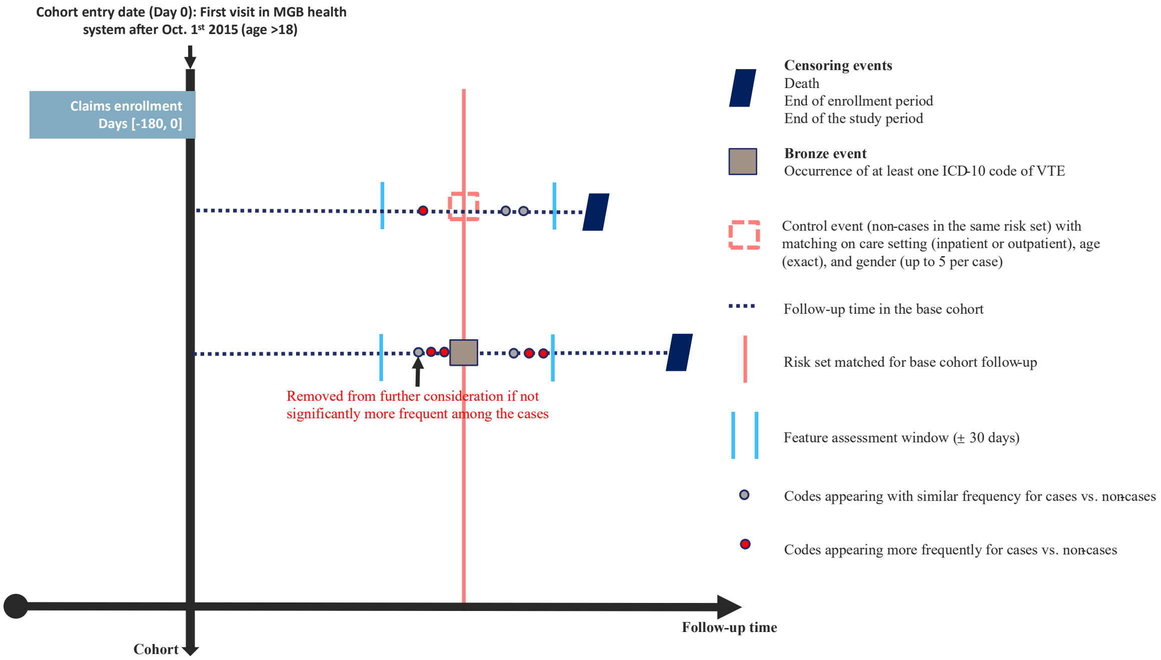


#### Appendix 4e. EHR-based feature accrual

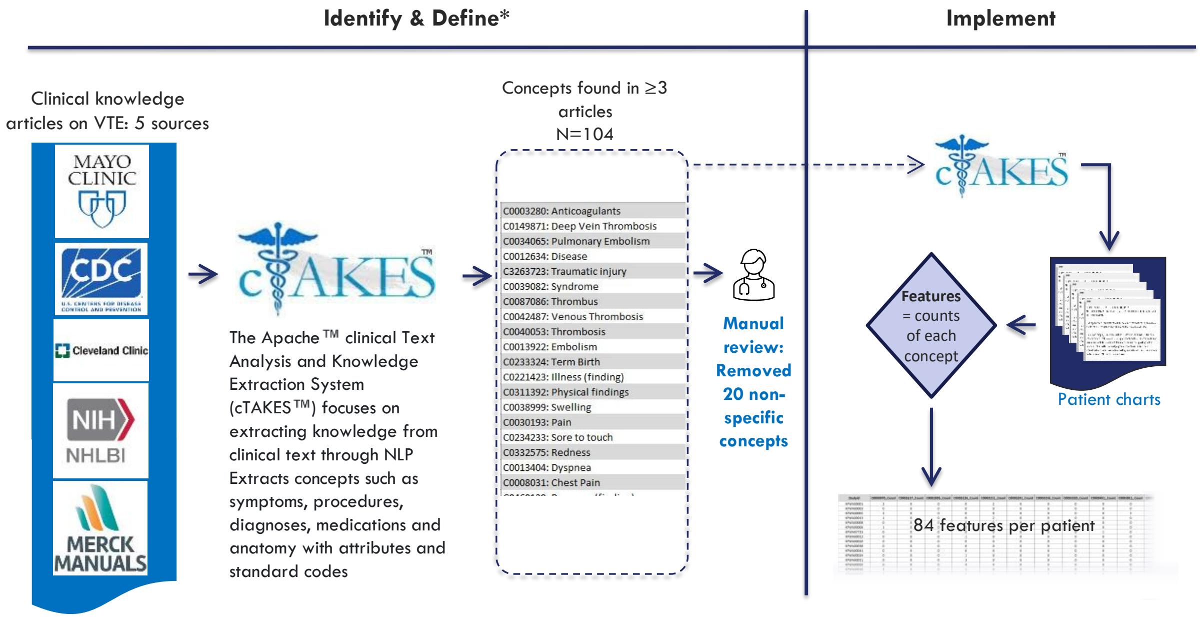


* Yu et al. JAMIA 2015

### Appendix 5. LLM information

Below is the detailed information on all LLMs used in this study. All models are evaluated on the validation set. The Qwen3.6-27B model is used for silver label generation, direct inference on the test set, and fine-tuning on the training set. The Qwen3-Next-80B-A3B-Thinking and Llama-3.3-70B-Instruct models are used for sensitivity analysis only.

| Model Name | Release Date | Model Link | Creator | Model Size (B) | Reasoning | Model License |
| --- | --- | --- | --- | --- | --- | --- |
| Llama-3.1-70B-Instruct | 7/16/2024 | Link | Meta-llama | 71 | No | Llama-3.1 |
| Llama-3.3-70B-Instruct | 11/26/2024 | Link | Meta-llama | 71 | No | Llama-3.3 |
| Qwen3-Next-80B-A3B-Instruct | 9/9/2025 | Link | Qwen | 81 | No | Apache-2.0 |
| Qwen3-Next-80B-A3B-Thinking | 9/9/2025 | Link | Qwen | 81 | Yes | Apache-2.0 |
| Qwen3.5-122B-A10B | 2/24/2026 | Link | Qwen | 125 | Yes | Apache-2.0 |
| Qwen3.5-27B | 2/24/2026 | Link | Qwen | 28 | Yes | Apache-2.0 |
| Qwen3.5-27B-Claude-4.6-Opus-Reasoning-Distilled | 3/6/2026 | Link | Jackrong | 28 | Yes | Apache-2.0 |
| gemma-4-31B-it | 4/2/2026 | Link | Google | 33 | Yes | Apache-2.0 |
| Qwen3.6-27B | 4/22/2026 | Link | Qwen | 28 | Yes | Apache-2.0 |

### Appendix 6. Parameter settings and package version

The study is conducted on an MGB server with an AMD EPYC 9654 96-Core Processor, 1.5 TB of RAM, and 8 NVIDIA H100 80GB HBM3 GPUs.

#### Appendix 6a. LLM inference

LLM inference is completed with CUDA 13.0 under bf16 data precision. Only zero-shot prompting is used. For LLM inference, we used vLLM[2] v0.20.0 and used greedy decoding with temperature = 0, top_p = None, top_k = None, and seed = 42 for reproducibility. For details about the setting of max_token_all, max_token_input, and max_token_output, please refer to the table below. The intuition is to ensure that the input text, especially the imaging report during the LLM silver generation, fits into the model. Also, if the model has thinking capability and is evaluated with thinking mode on, there should be enough tokens used for the model's thinking process generation. We have ensured that all input context is below 10,000 tokens, which guarantees that there will be no truncation of the input.

| Model Name | max_token_all | max_token_input | max_token_output |
| --- | --- | --- | --- |
| Llama-3.1-70B-Instruct | 128,000 | 118,000 | 10,000 |
| Llama-3.3-70B-Instruct | 128,000 | 118,000 | 10,000 |
| Qwen3-Next-80B-A3B-Instruct | 262,144 | 62,144 | 200,000 |
| Qwen3-Next-80B-A3B-Thinking | 262,144 | 62,144 | 200,000 |
| Qwen3.5-122B-A10B (Thinking) | 262,144 | 62,144 | 200,000 |
| Qwen3.5-122B-A10B (Non-Thinking) | 262,144 | 62,144 | 200,000 |
| Qwen3.5-27B (Thinking) | 262,144 | 62,144 | 200,000 |
| Qwen3.5-27B (Non-Thinking) | 262,144 | 62,144 | 200,000 |
| Qwen3.5-27B-Claude-4.6-Opus-Reasoning-Distilled (Thinking) | 262,144 | 62,144 | 200,000 |
| Qwen3.5-27B-Claude-4.6-Opus-Reasoning-Distilled (Non-Thinking) | 262,144 | 62,144 | 200,000 |
| gemma-4-31B-it (Thinking) | 262,144 | 62,144 | 200,000 |
| gemma-4-31B-it (Non-Thinking) | 262,144 | 252,144 | 10,000 |
| Qwen3.6-27B (Thinking) | 262,144 | 62,144 | 200,000 |
| Qwen3.6-27B (Non-Thinking) | 262,144 | 252,144 | 10,000 |

* Model names suffixed with “(Thinking)” mean that the model is evaluated with thinking mode on. Model names suffixed with “(Non-Thinking)” mean that the model is evaluated with thinking mode off.

#### Appendix 6b. Parameter setting and package version for LLM fine-tuning

LLM fine-tuning is completed with CUDA 13.0 under bf16 data precision. Only LoRA fine-tuning[3] is used. For LLM fine-tuning, we used ms-siwft[4] v4.3.0. A detailed parameter setting of the fine-tuning process, which is based on fine-tuning the LLM with the claims-only features on the composite silver labels, is displayed below. For the other three fine-tuning processes (claims & EHR features on the composite silver label, claims-only features on the LLM silver labels, and claims & EHR features on the LLM silver label), only the *dataset* parameter is explicitly changed.

| Parameter Name | Parameter Value |
| --- | --- |
| output_dir | /PHShome/bg615/project_desai/VTE_AFEP/Code/Paper/ms-swift/v5-20260615-194126 |
| per_device_train_batch_size | 1 |
| num_train_epochs | 1 |
| max_steps | -1 |
| learning_rate | 1e-05 |
| lr_scheduler_type | cosine |
| lr_scheduler_kwargs | None |
| warmup_steps | 0 |
| optim | adamw_torch_fused |
| optim_args | None |
| weight_decay | 0.1 |
| adam_beta1 | 0.9 |
| adam_beta2 | 0.95 |
| adam_epsilon | 1e-08 |
| optim_target_modules | None |
| gradient_accumulation_steps | 8 |
| average_tokens_across_devices | TRUE |
| max_grad_norm | 1 |
| label_smoothing_factor | 0 |
| bf16 | TRUE |
| fp16 | FALSE |
| bf16_full_eval | FALSE |
| fp16_full_eval | FALSE |
| tf32 | None |
| gradient_checkpointing | TRUE |
| gradient_checkpointing_kwargs | None |
| torch_compile | FALSE |
| torch_compile_backend | None |
| torch_compile_mode | None |

| | |
|---|---|
| use_liger_kernel | FALSE |
| liger_kernel_config | None |
| use_cache | FALSE |
| neftune_noise_alpha | None |
| torch_empty_cache_steps | None |
| auto_find_batch_size | FALSE |
| logging_strategy | steps |
| logging_steps | 1 |
| logging_first_step | TRUE |
| log_on_each_node | TRUE |
| logging_nan_inf_filter | TRUE |
| include_num_input_tokens_seen | FALSE |
| log_level | passive |
| log_level_replica | warning |
| disable_tqdm | None |
| report_to | ['tensorboard', 'wandb'] |
| run_name | /PHShome/bg615/project_desai/VTE_AFEP/Code/Paper/ms-swift/v5-20260615-194126 |
| project | huggingface |
| trackio_space_id | None |
| trackio_bucket_id | None |
| trackio_static_space_id | None |
| eval_strategy | steps |
| eval_steps | 50 |
| eval_delay | 0 |
| per_device_eval_batch_size | 1 |
| prediction_loss_only | FALSE |
| eval_on_start | FALSE |
| eval_do_concat_batches | TRUE |
| eval_use_gather_object | FALSE |
| eval_accumulation_steps | None |
| include_for_metrics | [] |
| batch_eval_metrics | FALSE |
| save_only_model | FALSE |
| save_strategy | steps |
| save_steps | 50 |
| save_on_each_node | FALSE |
| save_total_limit | 2 |
| enable_jit_checkpoint | FALSE |
| push_to_hub | FALSE |
| hub_token | None |
| hub_private_repo | None |
| hub_model_id | None |

| | |
| --- | --- |
| hub_strategy | every_save |
| hub_always_push | FALSE |
| hub_revision | None |
| load_best_model_at_end | FALSE |
| metric_for_best_model | loss |
| greater_is_better | FALSE |
| ignore_data_skip | FALSE |
| restore_callback_states_from_checkpoint | FALSE |
| full_determinism | FALSE |
| seed | 42 |
| data_seed | 42 |
| use_cpu | FALSE |
| accelerator_config | {'dispatch_batches': False} |
| parallelism_config | None |
| dataloader_drop_last | FALSE |
| dataloader_num_workers | 4 |
| dataloader_pin_memory | TRUE |
| dataloader_persistent_workers | FALSE |
| dataloader_prefetch_factor | None |
| remove_unused_columns | TRUE |
| label_names | None |
| train_sampling_strategy | random |
| length_column_name | length |
| ddp_find_unused_parameters | None |
| ddp_bucket_cap_mb | None |
| ddp_broadcast_buffers | None |
| ddp_static_graph | None |
| ddp_backend | None |
| ddp_timeout | 18000000 |
| fsdp | [] |
| fsdp_config | None |
| deepspeed | {'fp16': {'enabled': 'auto', 'loss_scale': 0, 'loss_scale_window': 1000, 'initial_scale_power': 16, 'hysteresis': 2, 'min_loss_scale': 1}, 'bf16': {'enabled': 'auto'}, 'zero_optimization': {'stage': 3, 'offload_optimizer': {'device': 'none', 'pin_memory': True}, 'offload_param': {'device': 'none', 'pin_memory': True}, 'overlap_comm': False, 'contiguous_gradients': True, 'sub_group_size': 1000000000.0, 'reduce_bucket_size': 'auto', 'zero_quantized_weights': False, 'zero_quantized_gradients': False, 'stage3_prefetch_bucket_size': 'auto', 'stage3_param_persistence_threshold': 'auto', 'stage3_max_live_parameters': 1000000000.0, 'stage3_max_reuse_distance': 1000000000.0, 'stage3_gather_16bit_weights_on_model_save': True}, 'gradient_accumulation_steps': 'auto', 'gradient_clipping': 'auto', 'steps_per_print': 2000, 'train_batch_size': 'auto', 'train_micro_batch_size_per_gpu': 'auto', 'wall_clock_breakdown': False} |
| debug | None |
| skip_memory_metrics | TRUE |
| do_train | FALSE |
| do_eval | FALSE |
| do_predict | FALSE |

| | |
|---|---|
| resume_from_checkpoint | None |
| warmup_ratio | 0.05 |
| logging_dir | /PHShome/bg615/project_desai/VTE_AFEP/Code/Paper/ms-swift/v5-20260615-194126/runs |
| local_rank | 0 |
| sortish_sampler | FALSE |
| predict_with_generate | FALSE |
| generation_max_length | None |
| generation_num_beams | None |
| generation_config | None |
| tuner_backend | peft |
| vit_gradient_checkpointing | FALSE |
| router_aux_loss_coef | 0 |
| enable_dft_loss | FALSE |
| enable_channel_loss | FALSE |
| safe_serialization | TRUE |
| max_shard_size | 5GB |
| check_model | TRUE |
| acc_strategy | token |
| train_dataloader_shuffle | TRUE |
| group_by_length | TRUE |
| max_epochs | None |
| aligner_lr | None |
| vit_lr | None |
| use_logits_to_keep | None |
| ds3_gather_for_generation | TRUE |
| resume_only_model | FALSE |
| optimizer | None |
| loss_type | None |
| eval_metric | None |
| callbacks | [] |
| early_stop_interval | None |
| eval_use_evalscope | FALSE |
| eval_dataset | [] |
| eval_dataset_args | None |
| eval_limit | None |
| eval_generation_config | None |
| extra_eval_args | None |
| tuner_type | lora |
| use_galore | FALSE |
| galore_target_modules | None |
| galore_rank | 128 |
| galore_update_proj_gap | 50 |
| galore_scale | 1 |

| | |
|---|---|
| galore_proj_type | std |
| galore_optim_per_parameter | FALSE |
| galore_with_embedding | FALSE |
| galore_quantization | FALSE |
| galore_proj_quant | FALSE |
| galore_proj_bits | 4 |
| galore_proj_group_size | 256 |
| galore_cos_threshold | 0.4 |
| galore_gamma_proj | 2 |
| galore_queue_size | 5 |
| lisa_activated_layers | 0 |
| lisa_step_interval | 20 |
| use_flash_ckpt | FALSE |
| use_ray | FALSE |
| ray_exp_name | None |
| device_groups | None |
| model | /netapp3/raw_data3/share/llm_public_host/Qwen3.6-27B |
| model_type | qwen3_5 |
| model_revision | None |
| task_type | causal_lm |
| torch_dtype | bfloat16 |
| attn_impl | None |
| experts_impl | None |
| new_special_tokens | [] |
| num_labels | None |
| problem_type | None |
| rope_scaling | None |
| device_map | None |
| max_memory | {} |
| max_model_len | None |
| local_repo_path | None |
| init_strategy | None |
| template | qwen3_5 |
| system | None |
| max_length | 2048 |
| truncation_strategy | delete |
| max_pixels | None |
| agent_template | None |
| norm_bbox | None |
| use_chat_template | TRUE |
| padding_side | right |
| padding_free | FALSE |
| loss_scale | ignore_empty_think |

| | |
|---|---|
| sequence_parallel_size | 1 |
| is_binary_loss_scale | None |
| template_backend | swift |
| response_prefix | None |
| enable_thinking | None |
| preserve_thinking | None |
| add_non_thinking_prefix | TRUE |
| dataset | ['/PHShome/bg615/project_desai/VTE_AFEP/Data/Paper/Baseline_SFT/VTE_baseline_composite_silver_claims_only_ms_swift.SFT.jsonl'] |
| val_dataset | [] |
| cached_dataset | [] |
| cached_val_dataset | [] |
| split_dataset_ratio | 0.2 |
| dataset_num_proc | 64 |
| load_from_cache_file | FALSE |
| dataset_shuffle | TRUE |
| val_dataset_shuffle | FALSE |
| streaming | FALSE |
| interleave_prob | None |
| stopping_strategy | first_exhausted |
| shuffle_buffer_size | 1000 |
| download_mode | reuse_dataset_if_exists |
| columns | {} |
| strict | FALSE |
| disable_auto_column_mapping | FALSE |
| model_name | None |
| model_author | None |
| custom_dataset_info | [] |
| quant_method | None |
| quant_bits | None |
| hqq_axis | None |
| bnb_4bit_compute_dtype | bfloat16 |
| bnb_4bit_quant_type | nf4 |
| bnb_4bit_use_double_quant | TRUE |
| bnb_4bit_quant_storage | None |
| max_new_tokens | 64 |
| temperature | 0 |
| top_k | None |
| top_p | None |
| repetition_penalty | None |
| num_beams | 1 |
| stream | FALSE |
| stop_words | [] |

| | |
|---|---|
| logprobs | FALSE |
| top_logprobs | None |
| structured_outputs_regex | None |
| adapters | [] |
| external_plugins | [] |
| custom_register_path | [] |
| model_kwargs | {} |
| enable_npu_model_patch | TRUE |
| load_args | FALSE |
| load_data_args | FALSE |
| packing | FALSE |
| packing_length | None |
| packing_num_proc | 1 |
| lazy_tokenize | FALSE |
| use_hf | FALSE |
| ignore_args_error | FALSE |
| use_swift_lora | FALSE |
| freeze_parameters | [] |
| freeze_parameters_regex | None |
| freeze_parameters_ratio | 0 |
| trainable_parameters | [] |
| trainable_parameters_regex | None |
| freeze_llm | FALSE |
| freeze_vit | TRUE |
| freeze_aligner | TRUE |
| target_modules | ['all-linear'] |
| target_regex | None |
| target_parameters | None |
| modules_to_save | [] |
| lora_rank | 8 |
| lora_alpha | 32 |
| lora_dropout | 0.05 |
| lora_bias | none |
| lora_dtype | None |
| lorap_lr_ratio | None |
| use_rslora | FALSE |
| use_dora | FALSE |
| lora_ga_batch_size | 2 |
| lora_ga_iters | 2 |
| lora_ga_max_length | 1024 |
| lora_ga_direction | ArB2r |
| lora_ga_scale | stable |
| lora_ga_stable_gamma | 16 |

| | |
| --- | --- |
| init_weights | TRUE |
| fourier_n_frequency | 2000 |
| fourier_scaling | 300 |
| boft_block_size | 4 |
| boft_block_num | 0 |
| boft_n_butterfly_factor | 1 |
| boft_dropout | 0 |
| vera_rank | 256 |
| vera_projection_prng_key | 0 |
| vera_dropout | 0 |
| vera_d_initial | 0.1 |
| adapter_act | gelu |
| adapter_length | 128 |
| adalora_target_r | 8 |
| adalora_init_r | 12 |
| adalora_tinit | 0 |
| adalora_tfinal | 0 |
| adalora_deltaT | 1 |
| adalora_beta1 | 0.85 |
| adalora_beta2 | 0.85 |
| adalora_orth_reg_weight | 0.5 |
| llamapro_num_new_blocks | 4 |
| llamapro_num_groups | None |
| reft_layer_key | None |
| reft_layers | None |
| reft_rank | 4 |
| reft_intervention_type | LoreftIntervention |
| reft_args | None |
| swanlab_token | None |
| swanlab_project | ms-swift |
| swanlab_workspace | None |
| swanlab_exp_name | None |
| swanlab_notification_method | None |
| swanlab_webhook_url | None |
| swanlab_secret | None |
| swanlab_sender_email | None |
| swanlab_receiver_email | None |
| swanlab_smtp_server | None |
| swanlab_smtp_port | None |
| swanlab_email_language | zh |
| swanlab_mode | cloud |
| add_version | TRUE |
| create_checkpoint_symlink | FALSE |

| | |
|---|---|
| zero_hpz_partition_size | None |
| deepspeed_autotp_size | None |
| swift_version | 4.3.0 |
| ckpt_dir | None |
| rank | 0 |
| global_world_size | 4 |
| local_world_size | 4 |
| model_suffix | Qwen3.6-27B |
| model_info | ModelInfo(model_type='qwen3_5', model_dir='/netapp3/raw_data3/share/llm_public_host/Qwen3.6-27B', torch_dtype=torch.bfloat16, max_model_len=262144, quant_method=None, quant_bits=None, rope_scaling=None, is_moe_model=False, is_multimodal=True, config=None, task_type='causal_lm', num_labels=None) |
| model_meta | ModelMeta(model_type='qwen3_5', model_groups=[ModelGroup(models=[Model(ms_model_id='Qwen/Qwen3.5-0.8B', hf_model_id='Qwen/Qwen3.5-0.8B', model_path=None, ms_revision=None, hf_revision=None), Model(ms_model_id='Qwen/Qwen3.5-2B', hf_model_id='Qwen/Qwen3.5-2B', model_path=None, ms_revision=None, hf_revision=None), Model(ms_model_id='Qwen/Qwen3.5-4B', hf_model_id='Qwen/Qwen3.5-4B', model_path=None, ms_revision=None, hf_revision=None), Model(ms_model_id='Qwen/Qwen3.5-9B', hf_model_id='Qwen/Qwen3.5-9B', model_path=None, ms_revision=None, hf_revision=None), Model(ms_model_id='Qwen/Qwen3.5-27B', hf_model_id='Qwen/Qwen3.5-27B', model_path=None, ms_revision=None, hf_revision=None), Model(ms_model_id='Qwen/Qwen3.5-27B-FP8', hf_model_id='Qwen/Qwen3.5-27B-FP8', model_path=None, ms_revision=None, hf_revision=None), Model(ms_model_id='Qwen/Qwen3.5-0.8B-Base', hf_model_id='Qwen/Qwen3.5-0.8B-Base', model_path=None, ms_revision=None, hf_revision=None), Model(ms_model_id='Qwen/Qwen3.5-2B-Base', hf_model_id='Qwen/Qwen3.5-2B-Base', model_path=None, ms_revision=None, hf_revision=None), Model(ms_model_id='Qwen/Qwen3.5-4B-Base', hf_model_id='Qwen/Qwen3.5-4B-Base', model_path=None, ms_revision=None, hf_revision=None), Model(ms_model_id='Qwen/Qwen3.5-9B-Base', hf_model_id='Qwen/Qwen3.5-9B-Base', model_path=None, ms_revision=None, hf_revision=None)], template='qwen3_5', ignore_patterns=None, requires=None, tags=[]), ModelGroup(models=[Model(ms_model_id='Qwen/Qwen3.6-27B', hf_model_id='Qwen/Qwen3.6-27B', model_path=None, ms_revision=None, hf_revision=None), Model(ms_model_id='Qwen/Qwen3.6-27B-FP8', hf_model_id='Qwen/Qwen3.6-27B-FP8', model_path=None, ms_revision=None, hf_revision=None)], template='qwen3_5', ignore_patterns=None, requires=None, tags=[])], loader=<class 'swift.model.models.qwen.Qwen3_5Loader'>, template='qwen3_5', model_arch=MultiModelKeys(arch_name='qwen2_vl', embedding=None, module_list=None, lm_head=None, q_proj=None, k_proj=None, v_proj=None, o_proj=None, attention=None, mlp=None, down_proj=None, qkv_proj=None, qk_proj=None, qa_proj=None, qb_proj=None, kv_proj=None, kva_proj=None, kvb_proj=None, language_model=['model.language_model', 'lm_head'], aligner=['model.visual.merger'], vision_tower=['model.visual'], generator=[]), mcore_model_type=None, architectures=['Qwen3_5ForConditionalGeneration'], additional_saved_files=[], torch_dtype=None, is_multimodal=True, is_reward=False, task_type=None, ignore_patterns=None, requires=['transformers>=5.0.0.dev', 'qwen_vl_utils>=0.0.14', 'decord'], tags=[]) |
| model_dir | /netapp3/raw_data3/share/llm_public_host/Qwen3.6-27B |
| template_meta | QwenTemplateMeta(template_type='qwen3_5', prefix=[], prompt=['<\|im_start\|>user\n{{QUERY}}<\|im_end\|>\n<\|im_start\|>assistant\n'], chat_sep=['<\|im_end\|>\n'], suffix=['<\|im_end\|>\n'], template_cls=<class 'swift.template.templates.qwen.Qwen3_5Template'>, system_prefix=['<\|im_start\|>system\n{{SYSTEM}}<\|im_end\|>\n'], default_system=None, auto_add_bos=False, stop_words=['<\|endoftext\|>'], agent_template='qwen3_5', is_thinking=True, thinking_prefix='<think>\n', non_thinking_prefix='<think>\n\n</think>\n\n', history_thinking_prefix='') |
| _val_dataset_exists | TRUE |
| hub | <class 'swift.hub.hub.MSHub'> |
| evaluation_strategy | steps |
| training_args | Seq2SeqTrainingArguments(output_dir='/PHShome/bg615/project_desai/VTE_AFEP/Code/Paper/ms-swift/v5-20260615-194126', per_device_train_batch_size=1, num_train_epochs=1.0, max_steps=-1, learning_rate=1e-05, lr_scheduler_type=<SchedulerType.COSINE: 'cosine'>, lr_scheduler_kwargs=None, warmup_steps=0.05, optim=<OptimizerNames.ADAMW_TORCH_FUSED: 'adamw_torch_fused'>, optim_args=None, weight_decay=0.1, adam_beta1=0.9, adam_beta2=0.95, adam_epsilon=1e-08, optim_target_modules=None, gradient_accumulation_steps=8, average_tokens_across_devices=None, max_grad_norm=1.0, label_smoothing_factor=0.0, bf16=True, fp16=False, bf16_full_eval=False, fp16_full_eval=False, tf32=None, gradient_checkpointing=True, gradient_checkpointing_kwargs=None, torch_compile=False, torch_compile_backend=None, torch_compile_mode=None, |

| | |
|---|---|
| | use_liger_kernel=False, liger_kernel_config=None, use_cache=False, neftune_noise_alpha=None, torch_empty_cache_steps=None, auto_find_batch_size=False, logging_strategy=<IntervalStrategy.STEPS: 'steps'>, logging_steps=1, logging_first_step=True, log_on_each_node=True, logging_nan_inf_filter=True, include_num_input_tokens_seen=None, log_level='passive', log_level_replica='warning', disable_tqdm=False, report_to=['tensorboard', 'wandb'], run_name='/PHShome/bg615/project_desai/VTE_AFEP/Code/Paper/ms-swift/v5-20260615-194126', project='huggingface', trackio_space_id=None, trackio_bucket_id=None, trackio_static_space_id=None, eval_strategy=<IntervalStrategy.STEPS: 'steps'>, eval_steps=50, eval_delay=0, per_device_eval_batch_size=1, prediction_loss_only=False, eval_on_start=False, eval_do_concat_batches=True, eval_use_gather_object=False, eval_accumulation_steps=None, include_for_metrics=[], batch_eval_metrics=False, save_only_model=False, save_strategy=<SaveStrategy.STEPS: 'steps'>, save_steps=50, save_on_each_node=False, save_total_limit=2, enable_jit_checkpoint=False, push_to_hub=False, hub_token=None, hub_private_repo=None, hub_model_id=None, hub_strategy=<HubStrategy.EVERY_SAVE: 'every_save'>, hub_always_push=False, hub_revision=None, load_best_model_at_end=False, metric_for_best_model='loss', greater_is_better=False, ignore_data_skip=False, restore_callback_states_from_checkpoint=False, full_determinism=False, seed=42, data_seed=42, use_cpu=False, accelerator_config=AcceleratorConfig(split_batches=False, dispatch_batches=False, even_batches=True, use_seedable_sampler=True, non_blocking=False, gradient_accumulation_kwargs=None, use_configured_state=False), parallelism_config=None, dataloader_drop_last=False, dataloader_num_workers=4, dataloader_pin_memory=True, dataloader_persistent_workers=False, dataloader_prefetch_factor=2, remove_unused_columns=False, label_names=None, train_sampling_strategy='random', length_column_name='length', ddp_find_unused_parameters=None, ddp_bucket_cap_mb=None, ddp_broadcast_buffers=None, ddp_static_graph=None, ddp_backend=None, ddp_timeout=18000000, fsdp=[], fsdp_config=None, deepspeed={'fp16': {'enabled': 'auto', 'loss_scale': 0, 'loss_scale_window': 1000, 'initial_scale_power': 16, 'hysteresis': 2, 'min_loss_scale': 1}, 'bf16': {'enabled': 'auto'}, 'zero_optimization': {'stage': 3, 'offload_optimizer': {'device': 'none', 'pin_memory': True}, 'offload_param': {'device': 'none', 'pin_memory': True}, 'overlap_comm': False, 'contiguous_gradients': True, 'sub_group_size': 1000000000.0, 'reduce_bucket_size': 'auto', 'zero_quantized_weights': False, 'zero_quantized_gradients': False, 'stage3_prefetch_bucket_size': 'auto', 'stage3_param_persistence_threshold': 'auto', 'stage3_max_live_parameters': 1000000000.0, 'stage3_max_reuse_distance': 1000000000.0, 'stage3_gather_16bit_weights_on_model_save': True}, 'gradient_accumulation_steps': 'auto', 'gradient_clipping': 'auto', 'steps_per_print': 2000, 'train_batch_size': 'auto', 'train_micro_batch_size_per_gpu': 'auto', 'wall_clock_breakdown': False}, debug=[], skip_memory_metrics=True, do_train=False, do_eval=True, do_predict=False, resume_from_checkpoint=None, warmup_ratio=0.05, logging_dir='/PHShome/bg615/project_desai/VTE_AFEP/Code/Paper/ms-swift/v5-20260615-194126/runs', local_rank=0, sortish_sampler=False, predict_with_generate=False, generation_max_length=None, generation_num_beams=None, generation_config=None, tuner_backend='peft', vit_gradient_checkpointing=False, router_aux_loss_coef=0.0, enable_dft_loss=False, enable_channel_loss=False, safe_serialization=True, max_shard_size='5GB', check_model=True, acc_strategy='token', train_dataloader_shuffle=True, group_by_length=True, max_epochs=None, aligner_lr=None, vit_lr=None, use_logits_to_keep=None, ds3_gather_for_generation=True, resume_only_model=False, optimizer=None, loss_type=None, eval_metric=None, callbacks=[], early_stop_interval=None, eval_use_evalscope=False, eval_dataset=[], eval_dataset_args=None, eval_limit=None, eval_generation_config=None, extra_eval_args=None, tuner_type='lora', use_galore=False, galore_target_modules=None, galore_rank=128, galore_update_proj_gap=50, galore_scale=1.0, galore_proj_type='std', galore_optim_per_parameter=False, galore_with_embedding=False, galore_quantization=False, galore_proj_quant=False, galore_proj_bits=4, galore_proj_group_size=256, galore_cos_threshold=0.4, galore_gamma_proj=2, galore_queue_size=5, lisa_activated_layers=0, lisa_step_interval=20, use_flash_ckpt=False) |

#### Appendix 6c. Parameter setting and package version for non-LLMs

For non-LLMs (logistic regression, XGBoost[5], and TabPFN[6]), scikit-learn v1.6.1 and tabpfn v7.0.1 were used. All input values underwent standard scaling before inputting to the model to prevent model predictions from being affected by the scale of the values. For logistic regression, we set *solver="lbfgs", max_iter=5000, and random_state=42*. For XGBoost, we set *n_estimators=100, max_depth=6, random_state=42, and eval_metric="auc"*. For TabPFN, we used the TabPFNClassifier of TabPFN-2.6 with all settings at default values.

### Appendix 7. Prompt for LLM selection and LLM silver label generation

Below is the prompt that is used to select the best-performing LLM on the validation set (N = 50 cases). This is also the prompt that is used to generate LLM silver labels.

**System:**

*Given the following imaging report, determine whether the report confirms or refutes venous thromboembolism (VTE) by following these rules:*

- *VTE includes both Deep vein thrombosis (DVT) and pulmonary embolism (PE). If DVT or PE is confirmed in the report, then consider the report as confirming VTE.*
- *Treat clearly positive wording (e.g., "acute DVT", "pulmonary embolus identified", "filling defect consistent with PE", "nonocclusive thrombus") as confirming VTE.*
- *Treat clearly negative wording (e.g., "no evidence of", "negative for", "no DVT/PE", "normal study") as refuting VTE.*
- *Incidental or historical mentions of VTE (e.g., "history of DVT", "prior PE") without current imaging evidence should not be considered as confirming VTE.*
- *Consider both the "impression/conclusion" and the "findings" sections of the report (if applicable). If they conflict, prioritize the result derived in the "impression/conclusion" section.*

*Return your answer in the following format. DO NOT GIVE ANY EXPLANATION:*
*VTE: Yes/No*

**User:**

[An imaging report] (Actual report not shown due to PHI)

### Appendix 8. Prompt for LLM fine-tuning and direct inference

Below are the prompts used for fine-tuning LLMs on the training set and direct inference on the test set (N = 150 cases). The prompts differ in whether EHR features (CUIs) are included.

#### Appendix 8a. Claims Only Features

**System:**

*Given the following information about a patient's claims codes, together with their English translation, extracted from the patient's claims data, determine whether the patient has venous thromboembolism (VTE):*
*Return your answer in the following format. DO NOT GIVE ANY EXPLANATION:*
*VTE: Yes/No*

**User (Example, for illustration purposes):**

*--- DX Codes ---*
*J90 (PLEURAL EFFUSION NOT ELSEWHERE CLASSIFIED): Absent in the patient's claims data*
*R590 (LOCALIZED ENLARGED LYMPH NODES): Present in the patient's claims data*
*T82868A (THROMBOSIS D/T VASC PROS DEVC IMPL & GFT INITIAL): Absent in the patient's claims data*
*R42 (DIZZINESS AND GIDDINESS): Absent in the patient's claims data*
*Z7901 (LONG TERM CURRENT USE OF ANTICOAGULANTS): Absent in the patient's claims data*
*Z4682 (ENCOUNTER FITTING & ADJUST NON-VASCULAR CATHETER): Absent in the patient's claims data*
*J181 (LOBAR PNEUMONIA UNSPECIFIED ORGANISM): Absent in the patient's claims data*
*K5901 (SLOW TRANSIT CONSTIPATION): Present in the patient's claims data*
*D689 (COAGULATION DEFECT, UNSPECIFIED): Absent in the patient's claims data*
*--- PX Codes ---*
*30233N1 (TRANSFUSION NONAUTO RED BLD CELLS PERIPH VN PERQ): Present in the patient's claims data*
*02HV33Z (INSERTION INFUSION DEVC SUPERIOR VENA CAVA PERQ): Absent in the patient's claims data*
*--- CPT Codes ---*
*93308 (ECHO TRNSTHORAC REAL-TIME; F/U-LTD): Absent in the patient's claims data*

*93970 (DUPLEX SCAN-EXTREM VEINS; CMPL): Absent in the patient's claims data*
*36556 (INSRT NON-TUNNL CNTRL CVC; 5/>): Present in the patient's claims data*
*93312 (ECHO TRNSESOPH; W/PROBE PLCMT-REPRT): Absent in the patient's claims data*
*96372 (THER/PROPH/DIAG INJ SC/IM): Absent in the patient's claims data*
*85390 (FIBRINOLYSN/COAGULOPATHY SCREEN): Present in the patient's claims data*
*86147 (CARDIOLIPIN ANTIBODY EACH IG CLASS): Absent in the patient's claims data*
*36620 (ART CATH-SAMPL-SEP PROC; PERQ): Absent in the patient's claims data*
*99292 (CRITICAL CARE E&M; EA ADD 30 MIN): Absent in the patient's claims data*
*88360 (MORPHOMTRIC ANALY TUMR IHC EA; MNL): Present in the patient's claims data*
*--- NDC Codes ---*
*00955100810 (Low Molecular Weight Heparin: enoxaparin sodium 80 mg/.8mL subcutaneous injection): Absent in the patient's claims data*
*50458057830 (Factor Xa Inhibitor: rivaroxaban 15 mg/1 oral tablet, film coated): Absent in the patient's claims data*
*00003089421 (Factor Xa Inhibitor: apixaban 5 mg/1 oral tablet, film coated): Present in the patient's claims data*
*--- Other Codes ---*
*ccid (claims control status code (0 = no diagnosis code for VTE, 1 = have diagnosis code for VTE)): 1*
*PE (pulmonary embolism (PE) outcome label (0 = no diagnosis code for PE, 1 = have diagnosis code for PE)): 1*
*DVT (deep vein thrombosis (DVT) outcome label (0 = no diagnosis code for DVT, 1 = have diagnosis code for DVT)): 1*
*Setting_IP (event type label (0 = outpatient events, 1 = hospitalized events)): 0*

#### Appendix 8b. Claims and EHR Features

**System:**

*Given the following information about a patient's claims codes and CUI (Concept Unique Identifier) codes, together with their English translation, extracted from the patient's claims and EHR data, determine whether the patient has venous thromboembolism (VTE):*
*Return your answer in the following format. DO NOT GIVE ANY EXPLANATION:*
*VTE: Yes/No*

**User (Example, for illustration purposes):**

*--- DX Codes ---*
*T82868A (THROMBOSIS D/T VASC PROS DEVC IMPL & GFT INITIAL): Absent in the patient's claims data*
*--- CPT Codes ---*
*93970 (DUPLEX SCAN-EXTREM VEINS; CMPL): Absent in the patient's claims data*
*96372 (THER/PROPH/DIAG INJ SC/IM): Absent in the patient's claims data*
*85390 (FIBRINOLYSN/COAGULOPATHY SCREEN): Present in the patient's claims data*
*36620 (ART CATH-SAMPL-SEP PROC; PERQ): Absent in the patient's claims data*
*--- NDC Codes ---*
*00955100810 (Low Molecular Weight Heparin: enoxaparin sodium 80 mg/.8mL subcutaneous injection): Absent in the patient's claims data*
*50458057830 (Factor Xa Inhibitor: rivaroxaban 15 mg/1 oral tablet, film coated): Present in the patient's claims data*
*00003089421 (Factor Xa Inhibitor: apixaban 5 mg/1 oral tablet, film coated): Absent in the patient's claims data*
*--- CUI Codes ---*
*C0003842 (Arteries): Appeared 10 time(s) in the patient's EHR notes*
*C0006826 (Malignant Neoplasms): Appeared 3 time(s) in the patient's EHR notes*
*C0013922 (Embolism): Appeared 0 time(s) in the patient's EHR notes*
*C0024109 (Lung): Appeared 2 time(s) in the patient's EHR notes*
*C0034065 (Pulmonary Embolism): Appeared 0 time(s) in the patient's EHR notes*
*C0040038 (Thromboembolism): Appeared 6 time(s) in the patient's EHR notes*
*C0042449 (Veins): Appeared 0 time(s) in the patient's EHR notes*
*C0087086 (Thrombus): Appeared 2 time(s) in the patient's EHR notes*
*C0149871 (Deep Vein Thrombosis): Appeared 2 time(s) in the patient's EHR notes*
*--- Other Codes ---*

*ccid (claims control status code (0 = no diagnosis code for VTE, 1 = have diagnosis code for VTE)): 1*
*PE (pulmonary embolism (PE) outcome label (0 = no diagnosis code for PE, 1 = have diagnosis code for PE)): 1*
*DVT (deep vein thrombosis (DVT) outcome label (0 = no diagnosis code for DVT, 1 = have diagnosis code for DVT)): 0*
*Setting_IP (event type label (0 = outpatient events, 1 = hospitalized events)): 1*

#### Appendix 9. Performance of the rule-based approach and LLMs on the validation set

Below is the performance of the rule-based approach and LLMs on the validation set (N = 50 cases), with the best-performing LLM selected as the one to generate LLM silver labels for the training set, while the worst-performing LLM is selected for sensitivity analysis. The “Rule-Based (Composite)” approach generated labels based on claims and EHR data: patients with an ICD-10 code for VTE (i.e., bronze positive) and a prescription fill for an anticoagulant medication within 30 days after the bronze index date in their claims data (denoted by “Rule-Based (Claims)”) OR have VTE-related terms mentioned on at least 2 EHR notes on separate days within 30 days before and after the bronze index date (denoted by “Rule-Based (EHR)”).

| Model Name | Accuracy (%) | F1 (%) | Precision (PPV) (%) | Recall (%) | NPV (%) |
| --- | --- | --- | --- | --- | --- |
| **Rule-Based Approach** | | | | | |
| Rule-Based (Claims) | 62.00 | 65.45 | 66.67 | 64.29 | 56.52 |
| Rule-Based (EHR) | 62.00 | 71.64 | 61.54 | 85.71 | 63.64 |
| Rule-Based (Composite) | 62.00 | 73.97 | 60.00 | 96.43 | 80.00 |
| **LLM** | | | | | |
| Llama-3.1-70B-Instruct | 98.00 | 98.25 | 96.55 | **100.00** | **100.00** |
| Llama-3.3-70B-Instruct | 94.00 | 94.92 | *90.32* | **100.00** | **100.00** |
| Qwen3-Next-80B-A3B-Instruct | **100.00** | **100.00** | **100.00** | **100.00** | **100.00** |
| Qwen3-Next-80B-A3B-Thinking | *92.00* | *92.86* | 92.86 | *92.86* | *90.91* |
| Qwen3.5-122B-A10B (Thinking) | 98.00 | 98.18 | **100.00** | 96.43 | 95.65 |
| Qwen3.5-122B-A10B (Non-Thinking) | **100.00** | **100.00** | **100.00** | **100.00** | **100.00** |
| Qwen3.5-27B (Thinking) | **100.00** | **100.00** | **100.00** | **100.00** | **100.00** |
| Qwen3.5-27B (Non-Thinking) | 98.00 | 98.18 | **100.00** | 96.43 | 95.65 |
| Qwen3.5-27B-Claude-4.6-Opus-Reasoning-Distilled (Thinking) | **100.00** | **100.00** | **100.00** | **100.00** | **100.00** |
| Qwen3.5-27B-Claude-4.6-Opus-Reasoning-Distilled (Non-Thinking) | 96.00 | 96.43 | 96.43 | 96.43 | 95.45 |
| gemma-4-31B-it (Thinking) | 96.00 | 96.30 | **100.00** | *92.86* | 91.67 |
| gemma-4-31B-it (Non-Thinking) | 98.00 | 98.25 | 96.55 | **100.00** | **100.00** |
| Qwen3.6-27B (Thinking) | **100.00** | **100.00** | **100.00** | **100.00** | **100.00** |
| Qwen3.6-27B (Non-Thinking) | **100.00** | **100.00** | **100.00** | **100.00** | **100.00** |

* Model names suffixed with “(Thinking)” mean that the model is evaluated with thinking mode on. Model names suffixed with “(Non-Thinking)” mean that the model is evaluated with thinking mode off. For LLMs, the best performance under each column is highlighted in bold text, and the worst performance under each column is highlighted in italic text.

### Appendix 10. Model Performances

Below are the detailed metrics (PPV, Accuracy, Recall, F1, AUROC, and AUPRC) of the models on the full test set (N = 494), the outpatient test set (N = 252), and the inpatient test set (N = 242), separated by the test set variant. All 95% confidence intervals are obtained by a stratified nonparametric bootstrap with 10,000 bootstrap samples.

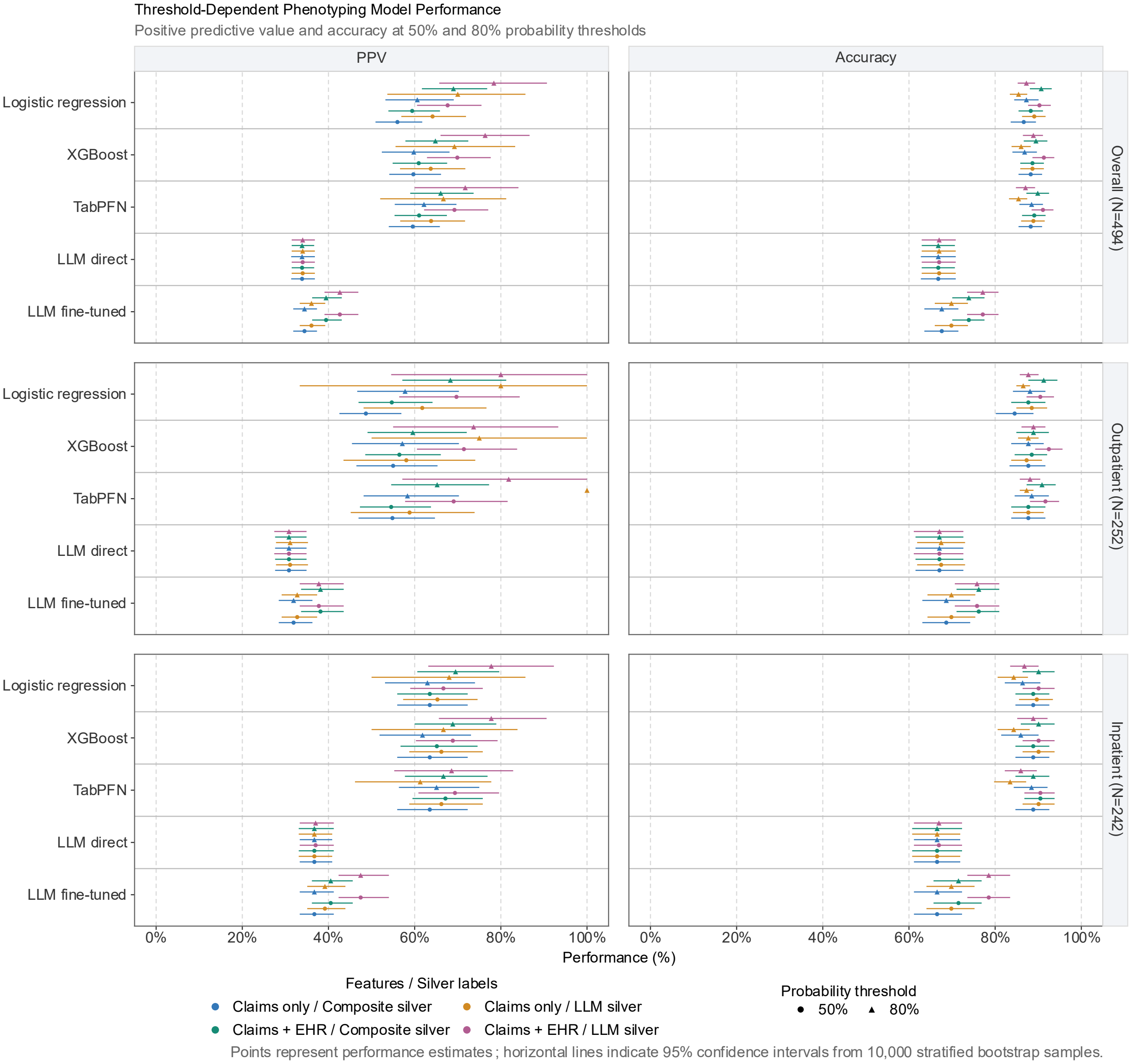

**Threshold-Dependent Phenotyping Model Performance**

Recall and F1 score at 50% and 80% probability thresholds

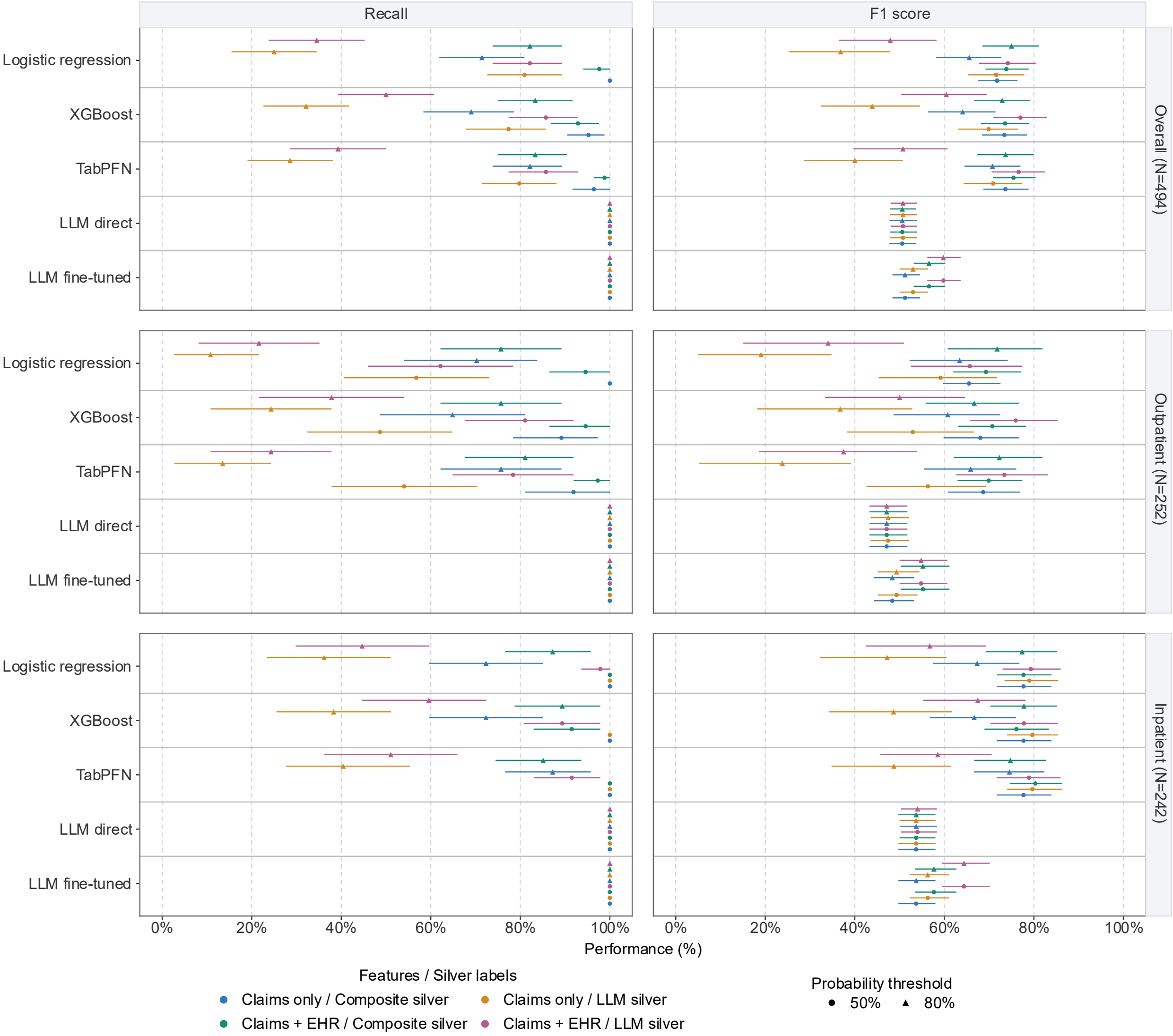


Points represent performance estimates; horizontal lines indicate 95% confidence intervals from 10,000 stratified bootstrap samples.

Threshold-Independent Phenotyping Model Discrimination

AUROC and AUPRC across the overall, outpatient, and inpatient test sets

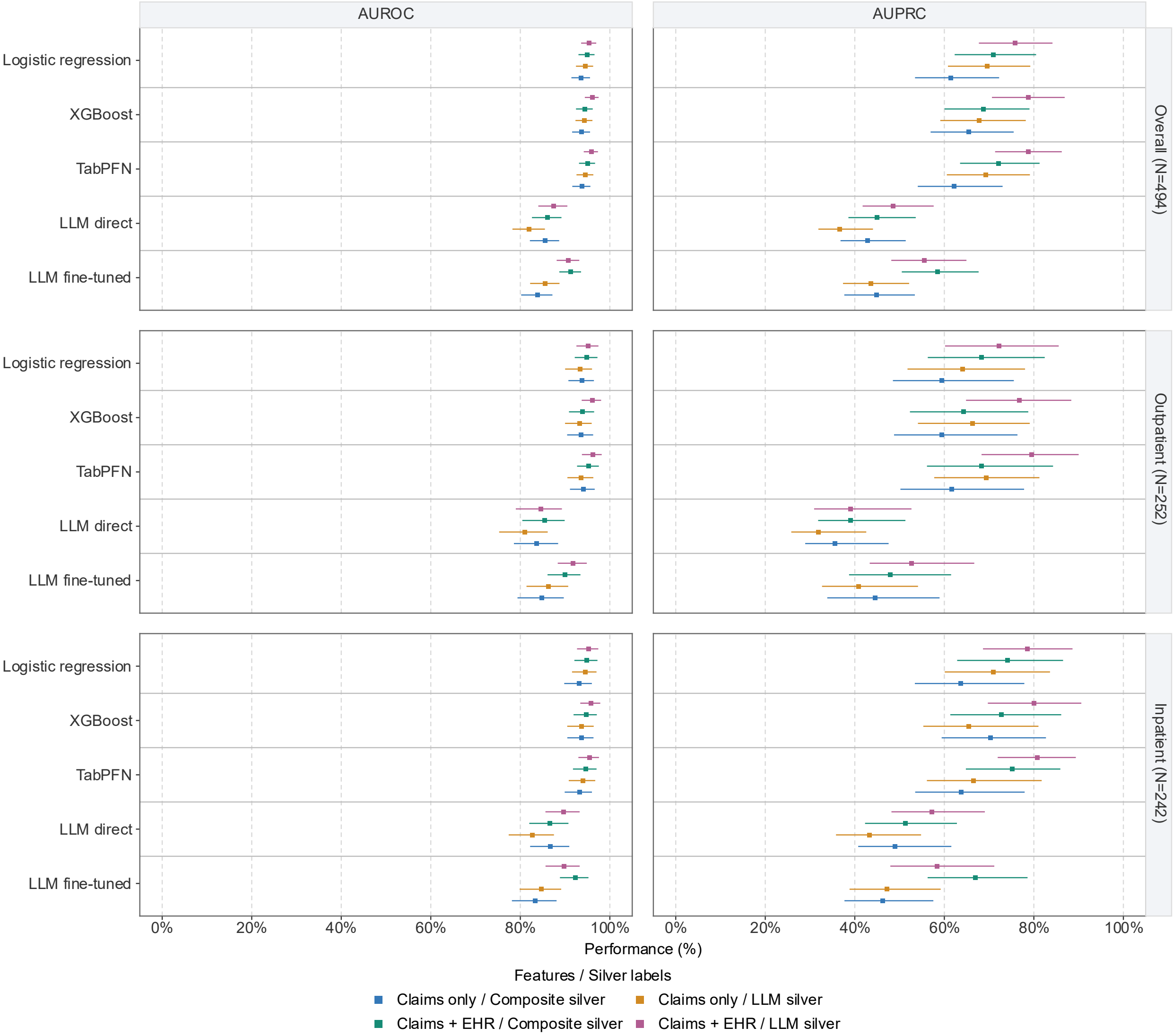



Points represent performance estimates; horizontal lines indicate 95% confidence intervals from 10,000 stratified bootstrap samples.

### Appendix 11. SHAP value calculation

For logistic regression and XGBoost[5], we used the Python *shap* package for SHAP value calculation[7]. Specifically, we used *shap.LinearExplainer* on the trained logistic regression model and *shap.TreeExplainer* on the XGBoost model. For TabPFN[6], we used the *interpretability.shap.get_shap_values* under TabPFN’s *tabpfn_extensions* package with the algorithm set to "permutation".
